# AI facial phenotyping informs variant classification in syndromic inborn errors of immunity

**DOI:** 10.64898/2026.12.08.26369484

**Authors:** Annabelle Arlt, Hannah Klinkhammer, Alexander Hustinx, Meghna Ahuja Bhasin, Adele V. Ruder, Aron Kirchhoff, Alina Kirchhoff, Sandra von Hardenberg, Carsten Speckmann, Maria Faßhauer, Paola Belleri, Peter Olbrich, Shahida Moosa, Birgit Zirn, Anna M. Cueto-González, Irene Valenzuela Palafoll, Elifcan Taşdelen, Isabella Borg, Valerie Cormier-Daire, Isabel Filges, Narcisse Elenga, Felipe Suarez, Giulia Severi, Teresa Carrión-Mera, Benjamin Fournier, Philip M. Boone, Patrick Edery, Audrey Putoux, Anne Dieux, Nicolas Noel, Chaim M. Roifman, Linda Vong, Marjolaine Willems, Gabriel Dejeans, Claire Poggi, Victoria G. Paul, Maria Accadia, Silvestre Cuinat, Sarah Wiethoff, Adelaide Peruzzi, Komal Uppal, Tilmann Kallinich, Kaan Boztug, Peter Krawitz, Tim Niehues

## Abstract

Syndromic inborn errors of immunity (IEI) are often recognized late, and genetic testing frequently returns variants of uncertain significance (VUS). Here we evaluated whether artificial intelligence (AI) facial phenotyping provides quantifiable diagnostic evidence across syndromic IEI. Frontal photographs of 606 patients with 22 syndromic IEI from 15 countries were analyzed with GestaltMatcher, retrained without any IEI, against a reference gallery of 253 non-IEI disorders. The correct disorder was ranked first in 28.5% of patients and within the top ten in 64.9%, 72-fold and 16-fold above chance. Calibrated to the Bayesian ACMG/AMP variant classification framework, facial similarity reached thresholds for moderate evidence in all 22 disorders and for strong evidence in 13. Performance reflected the coherence of each disorder’s facial endophenotype rather than its molecular pathway. A single photograph can thus add standardized phenotype evidence to variant interpretation and may shorten diagnostic delay in syndromic IEI.

## Introduction

A syndrome is a recognizable pattern of anomalies, morphologic or otherwise, that occur together in two or more organ systems ^1^. In syndromic Inborn errors of immunity (IEI), immune dysfunction and craniofacial dysmorphism arise together as manifestations of a single underlying molecular defect. The current IUIS classification encompasses 508 genetically defined IEI disorders organized in 10 categories; “combined immunodeficiencies with associated or syndromic features” constitutes an explicit dedicated category, while facial dysmorphisms are recorded as associated features across several additional categories, reflecting the breadth of syndromic presentations within the IEI spectrum ^2^. For generations, clinicians have used characteristic facial phenotypes to guide diagnosis, yet reliable recognition at a glance is achieved by only a few highly experienced examiners. Many syndromic IEI are extremely rare, their clinical features are variable and may evolve over time, and phenotypic overlap with other conditions can further obscure recognition, all of which contributes to diagnostic delay.

Computational approaches to facial phenotype recognition improve diagnostic performance across both known and novel disease entities ^3, 4^. By analyzing facial features systematically and reproducibly, these methods can capture subtle variations that may be imperceptible to clinicians, and, in the case of GestaltMatcher, can even recognize disorders not represented in the training data. The degree to which a shared genetic defect produces a recognizable and internally consistent facial pattern is termed endophenotype, varies across disorders and may be a principal determinant of diagnostic performance. The potential of AI-guided facial morphology recognition for syndromic IEI remains largely unexplored. Here, we apply GestaltMatcher to characterize facial gestalt patterns in syndromic IEI, synthesize average portraits for individual entities, and assess diagnostic performance.

## Methods

### Study design and patient cohort

We conducted a retrospective, international cohort study analyzing 606 patients with 22 syndromic IEI disorders, with a median age of 6 years (range 0.08-67.0), subdivided by different pathophysiological mechanisms (Table 1; Demographic details Supplementary Table S1).

**Table 1.** Selected Syndromic Inborn Errors of Immunity: Molecular, Clinical, and Immunological Characteristics.

| **Gene** | **Disorder (OMIM)** | **Key Clinical and Immunological Features** | **ClinVar VUS no./total (%)** |
|---|---|---|---|
| ***DNA Repair and Polymerase Defects*** |  |  |  |
| *POLE* | IMAGE-I syndrome (OMIM 618336) | Defective DNA replication machinery. Intrauterine growth retardation, metaphyseal dysplasia, adrenal hypoplasia, genital anomalies (males). Variable immunodeficiency with NK-cell deficiency; predisposition to EBV-associated lymphoma. | 5238/9974 (52) |
| *NBN* | Nijmegen breakage syndrome (OMIM 251260) | Defective DNA double-strand break repair. Microcephaly, growth retardation, radiosensitivity. Combined immunodeficiency; predisposition to lymphoid malignancies (>50%). | 1811/3669 (49) |
| *LIG4* | LIG4 syndrome (OMIM 606593) | Defective DNA ligation and V(D)J recombination. Microcephaly, growth retardation, radiosensitivity. Phenotype ranges from T<sup>−</sup>B<sup>−</sup>NK<sup>+</sup> SCID (null variants) to mild combined immunodeficiency (hypomorphic variants). | 364/879 (41) |
| *RECQL3* | Bloom syndrome (OMIM 210900) | Defective DNA helicase; elevated sister-chromatid exchanges. Short stature, photosensitivity. Hypogammaglobulinemia (IgM and IgA); predisposition to malignancies. | 2579/4863 (53) |
| *RECQL4* | Rothmund-Thomson syndrome (OMIM 268400) | Defective DNA helicase; impaired DNA replication fork stability and double-strand break repair. Poikiloderma, photosensitivity, sparse hair, short stature, skeletal anomalies, cataracts. Variable immunodeficiency with recurrent infections; predisposition to malignancies. | 2976/5533 (53) |
| *ATM* | Ataxia-telangiectasia (OMIM 208900) | Impaired DNA double-strand break signaling and repair. Progressive cerebellar ataxia, oculocutaneous telangiectasia, growth retardation, radiosensitivity. Combined immunodeficiency (low IgA, IgG subclasses, IgE) | 8419/19603 (43) |
| ***RNA Processing Defects*** |  |  |  |
| *RNU4ATAC* | MOPD1 (OMIM 210710) and Roifman syndrome (OMIM 616651) | Minor spliceosome defect (same gene, distinct phenotypes). MOPD1: severe microcephaly, short stature, spondyloepimetaphyseal dysplasia, cerebral malformations, high perinatal lethality; variable immunodeficiency.<br>Roifman syndrome: variable microcephaly, spondyloepiphyseal dysplasia, retinal dystrophy; predominantly antibody deficiency. | 186/247 (75)⍰* |
| *USB1* | Clericuzio-type poikiloderma with neutropenia (OMIM 604173) | Defective RNA 3′-end processing. Poikiloderma, chronic neutropenia, short stature. Susceptibility to infections; predisposition to myelodysplastic syndrome and acute myeloid leukemia. | 262/465 (56) |
| *SKIC2, SKIC3*†† | Trichohepatoenteric syndromes 1 and 2 (OMIM 222470/614602) | Defective cytoplasmic mRNA degradation<br>Intractable diarrhea, woolly hair, intrauterine growth restriction, liver disease. Hypogammaglobulinemia; combined immunodeficiency; recurrent infections. | 411/1239 (33), 439/1614 (31) |
| ***Chromatin Modification and Transcriptional Regulation*** |  |  |  |
| *KMT2A* | Wiedemann-Steiner syndrome (OMIM 605130) | Histone H3K4 methyltransferase deficiency. Short stature, hypertrichosis cubiti, developmental delay. Hypogammaglobulinemia; decreased switched memory B cells | 1798/3777 (48) |
| *KMT2D* | Kabuki syndrome 1 (OMIM 147920) | Histone H3K4 methyltransferase deficiency. Intellectual disability, skeletal anomalies, cardiac defects, cleft palate. Variable immunodeficiency. | 2224/6437 (35) |
| *KDM6A* | Kabuki syndrome 2 (OMIM 300867) | Histone H3K27 demethylase deficiency. Phenotype like Kabuki syndrome 1, often with more pronounced short stature. Variable immunodeficiency. | 558/1384 (40) |
| *CHD7* | CHARGE syndrome (OMIM 214800) | Chromodomain helicase DNA-binding protein deficiency. Coloboma, heart defects, choanal atresia, growth retardation, genital anomalies, ear anomalies with deafness. Variable T-cell deficiency. | 1483/3863 (38) |
| *BCL11B* | IMD49 (OMIM 617237) | T-cell transcription factor deficiency. Developmental delay, epilepsy, autism spectrum disorder. Severe T-cell depletion; combined immunodeficiency. | 372/838 (44) |
| *STAT3* | Hyper-IgE syndrome type 1 (HIES1) (OMIM 147060) | Impaired Th17-cell differentiation. Eczema, recurrent staphylococcal abscesses, pneumonia, skeletal anomalies. Markedly elevated IgE (>2000 IU per milliliter), eosinophilia. | 312/845 (37) |
| *TBX1*† | 22q11.2 deletion syndrome (OMIM 188400) | Thymic and parathyroid hypoplasia, cardiac outflow-tract defects, cleft palate, hypocalcemia. T-cell deficiency. | 569/1476 (39) |
| ***Vesicular Transport and Cell Signaling*** |  |  |  |
| *VPS13B* | Cohen syndrome (OMIM 216550) | Defective vacuolar protein sorting. Intellectual disability, microcephaly, progressive retinal dystrophy, hypotonia. Variable immunodeficiency; neutropenia. | 2482/6573 (38) |
| *IKBKG* | IMD33 (OMIM 300636) | NF-κB essential modulator deficiency. Hypodontia or conical teeth; growth delay; recurrent infections. Combined immunodeficiency. | 92/444 (21) |
| *FAT4*‡ | Hennekam lymphangiectasia-lymphedema syndrome 2 / Van Maldergem syndrome 2 (OMIM 616006/615546) | Defective planar cell polarity signaling. Intellectual disability, generalized lymphatic dysplasia, lymphedema, intestinal lymphangiectasia, skeletal anomalies. Variable immune features. | 1865/3253 (57) |
| *EPG5* | Vici syndrome (OMIM 615068) | Defective fusion between autophagosomes and lysosomes. Agenesis of the corpus callosum, cataracts, cardiomyopathy, skin hypopigmentation, progressive neurodegeneration, intellectual disability, microcephaly. Combined immunodeficiency | 1046/2776 (38) |
| ***Mitochondrial Dysfunction*** |  |  |  |
| *TAZ* | Barth syndrome (OMIM 302060) | Mitochondrial cardiolipin remodeling defect (TAZ acyltransferase). Cardiomyopathy, skeletal myopathy, growth retardation. Cyclic neutropenia. | 233/832 (28) |

ClinVar data accessed July 9th, 2026. VUS denotes variant of uncertain significance; SCID, severe combined immunodeficiency; MDS, myelodysplastic syndrome; AML, acute myeloid leukemia; NK, natural killer; NF-κB, nuclear factor kappa-B; IgE, immunoglobulin E; EBV, Epstein-Barr virus; IMD49, immunodeficiency 49; IMD33, immunodeficiency 33; MOPD1, microcephalic osteodysplastic primordial dwarfism type I; HIES1, hyper-IgE syndrome type 1; HKLLS2, Hennekam lymphangiectasia–lymphedema syndrome 2; VMLDS2, Van Maldergem syndrome 2.
\* Both MOPD1 and Roifman syndrome are caused by pathogenic variants in RNU4ATAC; the VUS proportion reflects the combined variant dataset for this gene.
† The 22q11.2 deletion syndrome is most commonly caused by a chromosomal microdeletion encompassing TBX1; VUS count reflects single-nucleotide variants in TBX1 annotated in ClinVar and does not capture copy-number variants.
‡ FAT4 variants cause two allelic conditions – Hennekam lymphangiectasia-lymphedema syndrome 2 and Van Maldergem syndrome 2 – which were combined in this analysis.
†† Trichohepatoenteric syndrome types 1 (TTC37) and 2 (SKIV2L) are caused by pathogenic variants in two subunits of the same molecular complex (the SKI complex) and are clinically indistinguishable, with identical facial phenotypes and a shared IUIS 2024 classification entry. We combined both subtypes into a single analytical entity

### Phenotyping algorithm and database

GestaltMatcher is a deep convolutional neural network for disorder classification based on frontal facial photographs, which are converted into a numerical representation in which faces with similar features cluster together. Cosine distance measures the similarity between two such representations, with smaller values indicating greater facial resemblance, and is robust to differences in photographic conditions across centers. Phenotypic similarity is quantified using cosine distance in the Clinical Face Phenotype Space (CFPS) with lower values indicating greater phenotypic similarity (see the Supplementary Appendix). The GestaltMatcher Database (GMDB) contains syndromic disorders and serves as the reference dataset for GestaltMatcher, used for training and performance evaluation. It comprises frontal facial photographs with confirmed diagnoses and clinical information standardized using Human Phenotype Ontology (HPO) terms, a controlled, hierarchical vocabulary for describing clinical features in a machine-readable format. Facial photographs carry inherent re-identification risk.

All images in the GestaltMatcher Database were contributed under institutional ethics approvals with informed consent for research use; no images were processed by third-party commercial services. GestaltMatcher operates as a locally deployable tool, enabling analysis without transmission of patient photographs to external servers. Ethics committee approval was obtained from the IRB of University Hospital Bonn (No. 386/17).

### Adaptation of algorithm for IEI recognition and data analysis

We implemented two critical modifications. First, we re-trained GestaltMatcher excluding all IEI disorders. Second, we created a dynamically adjusted IEI gallery set using leave-one-out iteration per disorder combined with a non-IEI gallery set containing 8,037 photographs from 6,039 individuals representing 253 disorders; the test set comprised single test images from 606 individuals across the 22 IEI disorders (see Supplementary Appendix). Top-N accuracy and median rank were assessed (see Supplementary Appendix). For each disorder, the Gestalt score was defined as the minimum cosine distance between an individual and all known cases of that disorder. Gestalt score thresholds were calibrated to the ACMG/AMP Bayesian framework yielding supporting (LR+ ≥2.08), moderate (LR+ ≥4.3), and strong (LR+ ≥18.7) evidence levels corresponding to the PP4 criterion ^5^. For this study, this statistical framework was adapted to determine whether facial phenotypic matches could achieve statistical thresholds comparable to established ACMG/AMP evidence criteria: supporting (likelihood ratio (LR+ ≥2.08), moderate (LR+ ≥4.3), strong (LR+ ≥18.7), and very strong (LR+ ≥350). These evidence levels correspond to the PP4 criterion of the ACMG/AMP variant classification framework and define a patient phenotype as highly specific for a disorder with a known genetic cause with supporting (LR+ ≥2.08), moderate (LR+ ≥4.3), and strong (LR+ ≥18.7) evidence strength. For each IEI cohort, we derived disorder-specific Gestalt score thresholds corresponding to the ACMG/AMP evidence levels (see Supplementary Appendix) and assessed the proportion of patients within the IEI cohort that reach each evidence level.

### Inter- and intra-cohort facial similarity analysis

Mean pairwise cosine distances within each IEI disorder were compared against a GMDB control distribution using linear regression (p<0.05 considered significant). Inter-disorder facial similarity was quantified as mean pairwise cosine distance between pairs of patients with different disorders.

### GestaltDM synthetic facial phenotypes

Synthetic patient portraits were generated using a diffusion-based approach to evaluate reproduction of characteristic disorder-specific facial phenotypes (Fig. 2, details in Supplementary Appendix). GestaltDM was trained on five disorders with well-characterized facial phenotypes and generated synthetic portraits that were evaluated by clinical experts against patient photographs from the same cohorts.

**Figure 1.**
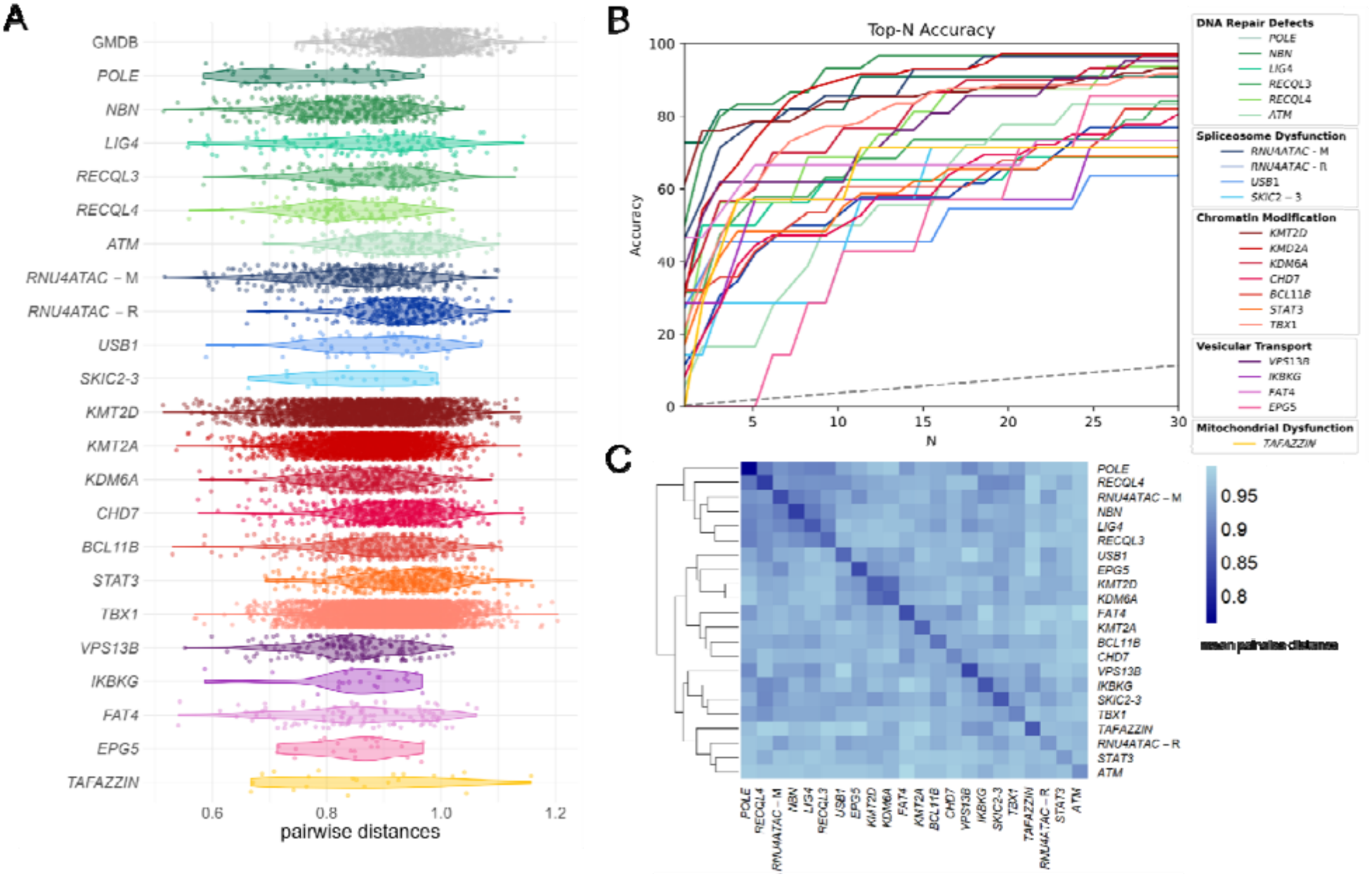
Analysis of inter- and intra-cohort pairwise distances. A) Violin plots of pairwise distances within different IEI syndromes. GMDB refers to 40 random patients from GMDB that were previously unseen by GestaltMatcher and that have different non IEI syndromes. All IEI disorders exhibit significantly lower mean pairwise distances compared to the GMDB cohort, indicating a disorder specific facial dysmorphism (p<0.001, linear regression). B) Top-N accuracy (%) of IEI syndromes according to the clustering approach of GestaltMatcher. Per disorder Top-N accuracy shown with colored lines, with a dashed gray line indicating the Top-N accuracy for random guessing. C) Heatmap of mean pairwise distance between IEI syndromes. Darker colour refers to a smaller mean pairwise distance, i.e. higher facial similarity. The phenotypic similarity of certain disease genes such as *KMT2D* and *KDM6A* causing Kabuki syndrome, are well established, while our analysis also suggests shared features for *POLE, VPS13B, IKBKG, RNU4ATAC-M, NBN, LIG4*, and *RECQL3*.

**Figure 2.**
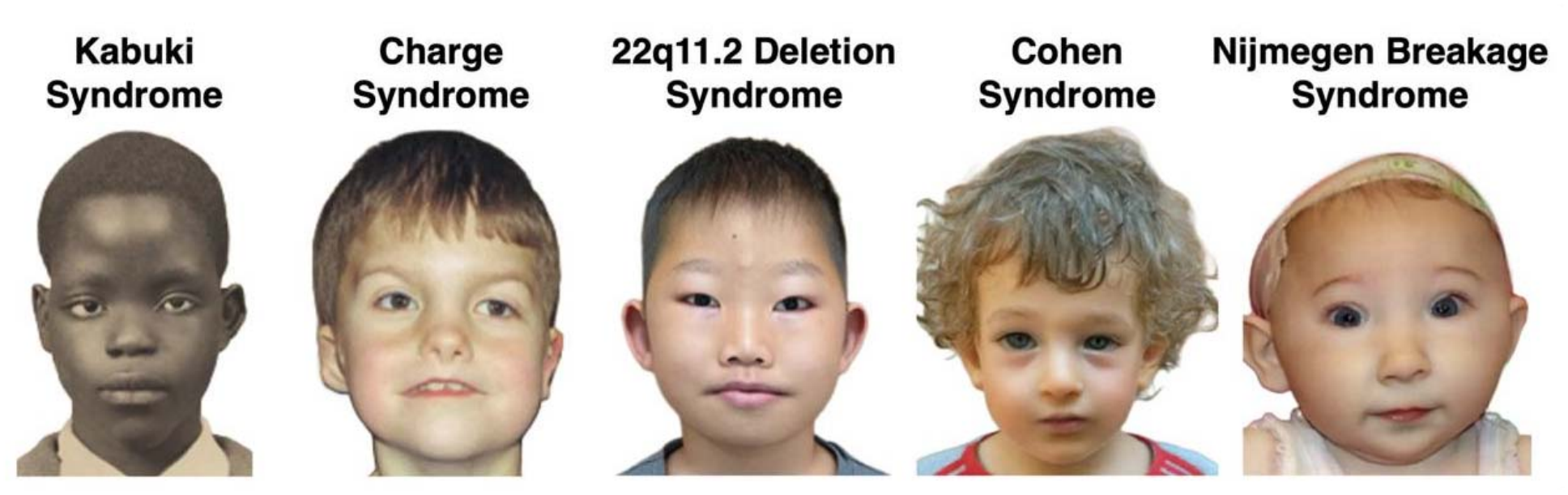
GestaltDM-generated synthetic portraits for five syndromic inborn errors of immunity (IEI). Kabuki syndrome: long palpebral fissures and highly arched eyebrows; CHARGE syndrome: downslanting palpebral fissures and facial asymmetry; 22q11.2 deletion syndrome: deeply set eyes and hypoplastic alae nasi; Cohen syndrome: almond-shaped eyes and short philtrum; Nijmegen breakage syndrome: upslanting palpebral fissures and micrognathia.

## Results

### Genetic variant profile

ClinVar is among the largest public repositories of clinically interpreted ACMG/AMP-classified variants, aggregating submissions from many diagnostic laboratories, expert panels, and research groups worldwide. The 21 genes underlying the 22 disorders collectively contain 81,138 variants in ClinVar. 35,768 variants (44.1%) are classified as variants of uncertain significance ranging from 21% IKBKG-associated Immunodeficiency (IMD33) to 68% (RNU4ATAC-opathy). A considerable number of disorders (6/22) exhibit VUS proportions exceeding 50%: IMAGE-I (52%), Rothmund-Thomson (55%) and Bloom syndromes (53%), Clericuzio-type poikiloderma with neutropenia (56%), Hennekam lymphangiectasia-lymphedema (57%), and RNU4ATAC-opathy (68%) (Table S2).

### Overall GestaltMatcher performance

Across 606 patients with 22 syndromic IEI disorders, GestaltMatcher achieved strong diagnostic evidence (LR+ ≥18.7) in 13 disorders. Nijmegen breakage syndrome showed the highest proportion of patients reaching strong evidence (83.5%), followed by IMAGE-I syndrome (82.7%) and MOPD1 (76.8%). Nine disorders did not achieve a statistically significant strong evidence threshold (ataxia-telangiectasia, Roifman syndrome, CHARGE syndrome, Hyper-IgE syndrome 1, 22q11.2 deletion syndrome, trichohepatoenteric syndrome, Vici syndrome, IMD33, and Barth syndrome). Moderate evidence (LR+ ≥4.3) was attained across all 22 disorders, ranging from 9.2% of patients (IMAGE-I syndrome) to 99.3% (Vici syndrome). Top-1 accuracy denotes the proportion of patients for whom GestaltMatcher ranked the correct diagnosis first among all 253 candidate disorders; Top-10 accuracy denotes the proportion for whom the correct diagnosis appeared within the top 10 ranked predictions. Overall top-1 accuracy was 28.5% and top-10 accuracy 64.9%, outperforming random chance by factors of 72 and 16, respectively. Detailed performance metrics are presented in Table 2 and Supplementary Tables S3 and S4.

**Table 2.** GestaltMatcher Diagnostic Performance and Facial Phenotype Evidence Strength Across 22 Syndromic Inborn Errors of Immunity.

| **Disorder** | **No.** | **Average Gestalt score** \* | **Moderate**<br>Evidence (%) † | **Strong**<br>Evidence (%) † | **Top-1**<br>(%) \*\* | **Top-10**<br>(%) \*\* | **Median**<br>Rank |
|---|---|---|---|---|---|---|---|
| ***DNA Repair and Polymerase Defects*** |  |  |  |  |  |  |  |
| IMAGE-I syndrome (*POLE*) | 11 | 0.648 | 9.2 | 82.7 | 72.7 | 81.8 | 1.0 |
| Nijmegen breakage syndrome (*NBN*) | 30 | 0.644 | 12.6 | 83.5 | 50.0 | 93.3 | 1.5 |
| LIG4 syndrome (*LIG4)* | 16 | 0.702 | 16.8 | 45.5 | 31.3 | 62.5 | 4.0 |
| Bloom syndrome (*RECQL3*) | 19 | 0.718 | 29.5 | 46.9 | 31.6 | 63.2 | 4.0 |
| Rothmund-Thomson syndrome (*RECQL4*) | 16 | 0.697 | 58.0 | 33.3 | 18.8 | 68.8 | 3.0 |
| Ataxia-telangiectasia (*ATM*) | 18 | 0.770 | 67.9 | — | 5.6 | 50.0 | 10.5 |
| ***RNA Processing Defects*** |  |  |  |  |  |  |  |
| MOPD1 (*RNU4ATAC*) | 28 | 0.641 | 18.5 | 76.8 | 46.4 | 85.7 | 2.0 |
| Roifman syndrome (*RNU4ATAC*) | 26 | 0.736 | 19.5 | — | 11.5 | 53.8 | 8.5 |
| Clericuzio syndrome (*USB1*) | 11 | 0.686 | 86.9 | — | 27.3 | 45.5 | 16.0 |
| Trichohepatoenteric syndrome (*SKIC2/SKIC3*) § | 7 | 0.736 | 62.6 | — | 14.3 | 42.9 | 11.0 |
| ***Chromatin Modification and Transcriptional Regulation*** |  |  |  |  |  |  |  |
| Kabuki syndrome 1 (*KMT2D*) | 75 | 0.648 | 18.0 | 66.6 | 61.3 | 84.0 | 1.0 |
| Wiedemann-Steiner syndrome (*KMT2A*) | 72 | 0.669 | 56.3 | 34.8 | 30.6 | 90.3 | 2.0 |
| Kabuki syndrome 2 (*KDM6A*) | 30 | 0.694 | 42.6 | 42.8 | 33.3 | 76.7 | 3.0 |
| CHARGE syndrome (*CHD7*) | 36 | 0.729 | 44.7 | — | 8.3 | 50.0 | 10.5 |
| IMD49 (*BCL11B*) | 28 | 0.705 | 39.8 | 25.1 | 32.1 | 60.7 | 7.5 |
| HIES1 (*STAT3*) | 29 | 0.771 | 51.3 | — | 17.2 | 55.2 | 10.0 |
| 22q11.2 deletion syndrome (*TBX1*) | 97 | 0.704 | 66.9 | — | 21.6 | 77.3 | 4.0 |
| ***Vesicular Transport and Cell Signaling*** |  |  |  |  |  |  |  |
| Cohen syndrome (*VPS13B*) | 21 | 0.688 | 26.6 | 55.9 | 38.1 | 61.9 | 2.0 |
| IMD33 (*IKBKG)* | 7 | 0.719 | 49.6 | — | 28.6 | 57.1 | 5.0 |
| HKLLS2/VMLDS2 (*FAT4*) | 15 | 0.671 | 18.1 | 51.5 | 46.7 | 66.7 | 3.0 |
| Vici syndrome (*EPG5*) | 7 | 0.735 | 99.3 | — | 0.0 | 42.9 | 15.0 |
| ***Mitochondrial Dysfunction*** |  |  |  |  |  |  |  |
| Barth syndrome (*TAZ*) | 7 | 0.736 | 34.3 | 40.0 | 0.0 | 57.1 | 4.0 |

Diagnostic performance and ACMG/AMP-calibrated evidence levels were evaluated in 606 patients with 22 genetically confirmed syndromic IEI disorders. Disorders are grouped by pathophysiological category. HIES1, hyper-IgE syndrome type 1; HKLLS2, Hennekam lymphangiectasia–lymphedema syndrome 2; IMD33, immunodeficiency 33; IMD49, immunodeficiency 49; LR+, positive likelihood ratio; MOPD1, microcephalic osteodysplastic primordial dwarfism type I; VMLDS2, Van Maldergem syndrome 2.
\* Average Gestalt score: indicator of phenotypic similarity (range 0-2; lower values indicate greater similarity), calculated as the average of the cosine distances between each test patient and the most similar patient in the respective cohort.
\*\* Top-1 accuracy indicates the percentage of patients for whom GestaltMatcher ranked the correct diagnosis first among 272 candidate disorders; Top-10 accuracy indicates the percentage for whom the correct diagnosis appeared within the top 10 ranked predictions. Under random selection from a gallery of 272 disorders, expected Top-1 accuracy is 0.37% and expected Top-10 accuracy is 3.68%.
† Moderate and strong evidence: positive likelihood ratio (LR+) ≥4.3 and LR+ ≥18.7, respectively. Thresholds were calibrated to the Bayesian ACMG/AMP variant classification framework.<sup>1</sup> LR+ is evaluable for thresholds with at least 10 individuals (IEI patients or GMDB controls) with a Gestalt score below the threshold. Evidence level requires a 95% confidence interval lower bound exceeding LR+ ≥4.3 (moderate) or LR+ ≥18.7 (strong). A dash (—) indicates that no threshold fulfilling these requirements could be found.
§ Trichohepatoenteric syndrome types 1 (TTC37/SKIC3; OMIM 222470) and 2 (SKIV2L/SKIC2; OMIM 614602) were combined into a single analytical entity on the basis of identical clinical phenotype and shared IUIS 2024 classification.

### Facial phenotype evidence strength across pathophysiological categories

Strong diagnostic evidence (LR+ ≥18.7) and top-N accuracy varied markedly across disorders and were associated with within-disorder facial gestalt coherence rather than pathophysiological category (Table 2; Supplementary Tables S3 and S4). Within DNA repair disorders, IMAGE-I syndrome and Nijmegen breakage syndrome achieved the highest strong-evidence rates (82.7% and 83.5% of patients) and Top-10 accuracy (81.8% and 93.3%), reflecting stereotyped craniofacial features including severe microcephaly and proportionate growth retardation. LIG4 syndrome, Bloom syndrome, and Rothmund-Thomson syndrome reached strong evidence in 45.5%, 46.9%, and 33.3% of patients, respectively. Ataxia-telangiectasia did not achieve a validated strong-evidence threshold, consistent with greater phenotypic heterogeneity. Among RNA processing disorders, MOPD1 achieved strong evidence in 76.8% of patients (Top-10 accuracy 85.7%, RNU4ATAC-M). Roifman syndrome (RNU4ATAC-R) is caused by variants in the same gene (*RNU4ATAC*) at different positions but did not reach strong evidence for any patient, reflecting distinct facial phenotypic consequences of allelic heterogeneity within a non-coding RNA. In the chromatin modification category, GestaltMatcher yielded higher accuracy and evidence levels for Kabuki syndrome 1 (*KMT2D*) than for Kabuki syndrome 2 (*KDM6A*) (Top-1 accuracy 61.3% vs. 33.3%, strong evidence 66.6% vs. 42.8%). However, both syndromes showed considerable inter-cohort facial similarity (Fig. 1C), leading to a constrained discrimination between these locus-heterogeneous disorders. Wiedemann-Steiner syndrome (*KMT2A*) achieved strong evidence in 34.8% of patients with a Top-10 accuracy of 90.3%. Cohen syndrome (*VPS13B*) achieved the highest strong-evidence rate in the vesicular transport category (55.9%), while Hennekam/Van Maldergem syndrome (*FAT4*) reached 51.5%. Despite the small cohort size, Barth syndrome (*TAZ*;) achieved strong evidence in 40.0% of patients indicating a distinguishable facial phenotype.

### Inter- and intra-cohort facial similarities

All IEI disorders showed significantly lower intra-cohort pairwise distances compared to a GMDB control cohort (p<0.001, linear regression), confirming disorder-specific facial dysmorphism. Kabuki syndrome 1 and Kabuki syndrome 2 showed low inter-cohort distance consistent with their shared phenotypic series. IMAGE-I syndrome, Cohen syndrome, IKBKG-associated Immunodeficiency IMD33, MOPD1, Nijmegen breakage syndrome, LIG4 syndrome, and Bloom syndrome formed a distinct cluster characterized by lower inter-cohort distances, reflecting convergent microcephalic features (Fig. 1). HPO annotation analysis revealed overlap between neurodevelopmental and immune system facial phenotypes across IEI cases (see Supplemenatl Appendix).

### GestaltDM synthetic facial phenotypes

The close correspondence validates that GestaltDM has learned disorder-specific facial structure rather than generating arbitrary images, supporting its use as reference material for clinician training and as a potential source of synthetic training data for disorders with limited real-world cases (Fig. 2).

### Implications for variant evaluation

Based on the diagnostic accuracy of GestaltMatcher demonstrated above, we propose a re-evaluation of current practice when faced with a variant in a patient with a peculiar facial gestalt and/or other syndromic features. Figure 3 illustrates three clinical scenarios in which GestaltMatcher-derived facial phenotype evidence integrates with variant classification under the ACMG/AMP point-based system ^6^. The ACMG/AMP point-based system is a widely used framework in clinical genetics that assigns standardized evidence scores to determine whether a DNA variant is disease-causing. In this system, facial phenotype similarity to a reference cohort fulfills the PP4 criterion (patient phenotype highly specific for a disorder with a defined genetic cause), contributing 1, 2, or 4 points at supporting, moderate, or strong evidence strength, respectively. In the first scenario, a nonsense variant initially classified as Likely Pathogenic (score 9) is reclassified as Pathogenic (score 13) when strong facial phenotype evidence adds 4 points. In the second, a missense variant of uncertain significance (score 5) is reclassified as Likely Pathogenic (score 9) through the same mechanism. In the third scenario, a deeply intronic variant is undetectable by standard gene-panel sequencing and identified only by genome sequencing. It cannot be evaluated by standard sequence-based criteria alone; facial phenotype evidence may provide additional support for pathogenicity in this setting, where conventional classification criteria are limited

**Figure 3.**
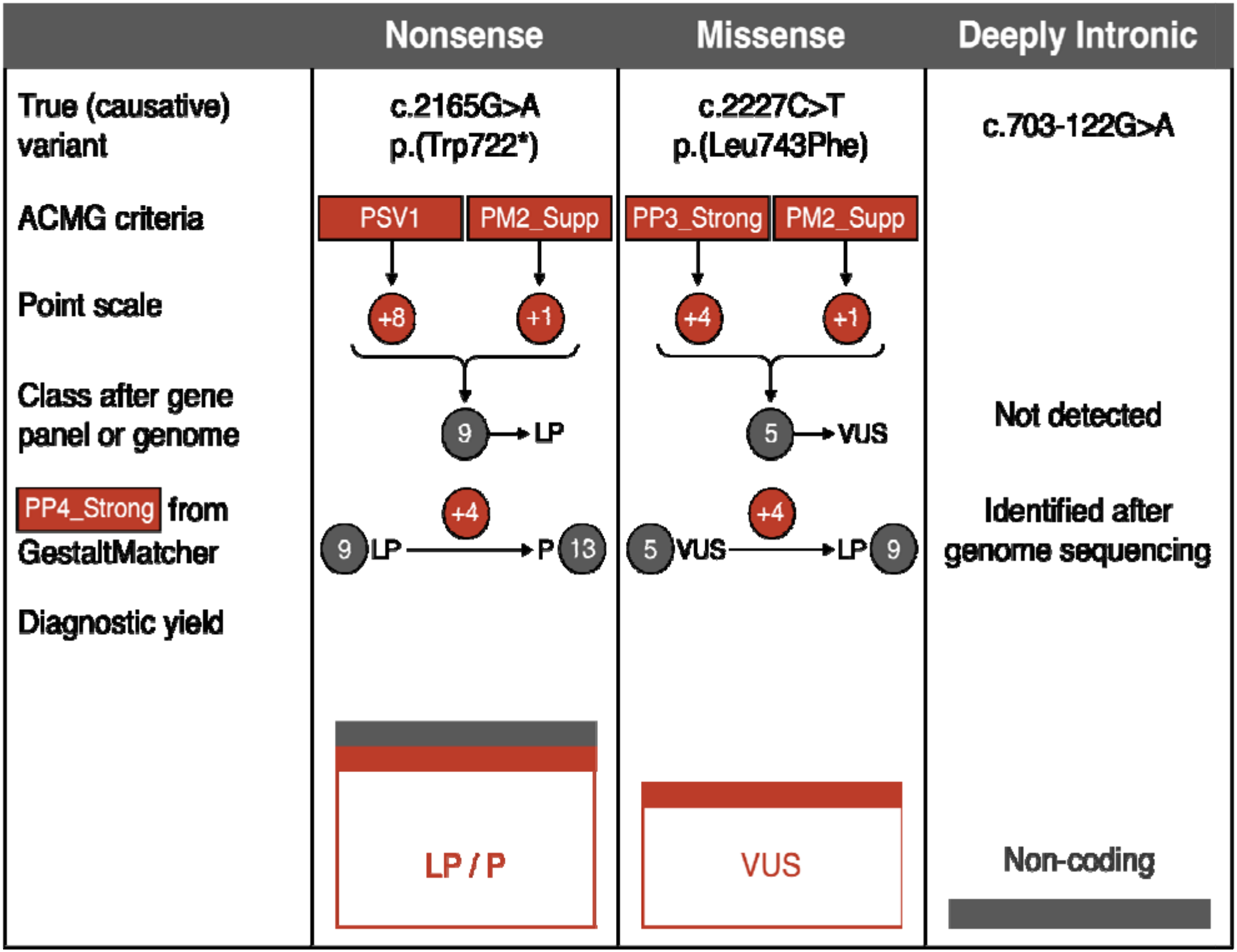
Contribution of Facial Phenotype Analysis to Variant Classification in Syndromic Inborn Errors of Immunity. GestaltMatcher facial phenotype analysis may provide sequence-independent evidence that contributes to variant reclassification under the ACMG/AMP point-based scoring system in three clinical scenarios. In each scenario, a strong phenotypic match between the patient’s facial gestalt and a disorder-specific reference portrait fulfills the PP4 criterion at supporting, moderate, or strong evidence strength, adding 1, 2, or 4 points to the variant score, respectively. In Panel A, a nonsense variant [c.2165G>A, p.(Trp722*)] meets the PVS1 criterion and is initially classified as Likely Pathogenic (total score 9). Facial phenotype evidence at strong strength adds 4 points, upgrading the classification to Pathogenic (total score 13). In Panel B, a missense variant [c.2227C>T, p.(Leu743Phe)] is initially classified as a Variant of Uncertain Significance (total score 5). Facial phenotype evidence at moderate strength adds 4 points, reclassifying the variant as Likely Pathogenic (total score 9). In Panel C, a deeply intronic variant [c.703-122G>A], undetectable by gene-panel sequencing and identified only by genome sequencing, cannot be classified by sequence-based criteria alone. Facial phenotype evidence provides orthogonal supporting evidence for pathogenicity. ACMG/AMP denotes American College of Medical Genetics and Genomics/Association for Molecular Pathology; LP, Likely Pathogenic; P, Pathogenic; PP4, phenotype specificity criterion (patient’s phenotype is highly specific for 14a disease with a defined genetic etiology, constituting supporting-level evidence for pathogenicity); PVS1, predicted loss-of-function criterion (null variant in a gene where loss of function is a known disease mechanism, constituting very strong evidence for pathogenicity, +8 points); and VUS, Variant of Uncertain Significance.

## Discussion

Facial morphology is a direct product of embryological morphogenesis ^7^. Defective chromatin modification, DNA repair, RNA processing, and vesicular transport/cell signaling underlie the 22 disorders and will disrupt craniofacial development. In this cohort, accuracy of GestaltMatcher was influenced more by within-disorder facial gestalt coherence than pathophysiological category. Stereotyped craniofacial signatures such as IMAGE-I syndrome and Nijmegen breakage syndrome, consistently achieved strong evidence thresholds, whereas those with pleiotropic or highly variable facial expressivity, including CHARGE syndrome and HIES1, did not. Inter-cohort distance analysis confirmed that pathophysiological boundaries are not absolute. Convergent features include microcephaly, midface hypoplasia, and growth retardation, consistent with shared cellular proliferation defects and genomic instability, partially constrain disorder-specific discrimination within this phenotypic cluster.

A detailed discussion of performance across individual pathophysiological categories is provided in the Supplementary Appendix. The association of performance with within-disorder facial gestalt coherence rather than pathophysiological category is consistent with the concept of a facial endophenotype, which is a heritable, quantifiable trait on the pathway between genotype and overt clinical syndrome that captures the degree to which a shared genetic defect produces a recognizable and internally consistent facial signature ^8^. Disorders characterized by high facial endophenotype coherence, such as IMAGE-I syndrome and Nijmegen breakage syndrome, achieved the highest evidence levels, whereas disorders with pleiotropic craniofacial expressivity, such as CHARGE syndrome and HIES1, did not, irrespective of underlying molecular pathway. Recognition of facial endophenotype coherence may even allow for better recognition of previously unknown syndromic IEI.

The substantial overlap between neurodevelopmental and immunological phenotypic features observed in HPO annotation analysis may reflect shared molecular underpinnings rather than categorically distinct domains, a biological continuum that GestaltMatcher’s CFPS appears to capture; future iterations incorporating richer HPO-coded data may further improve specificity for syndromic IEIs.

Several limitations must be acknowledged. Disorder selection based on clinical expertise and GMDB availability means rare or recently characterized syndromic IEI are underrepresented, and publication and referral bias toward phenotypically striking cases may lead to overestimation of performance in unselected clinical series. Image quality and lighting varied across contributing centers, as photographs were obtained in routine clinical rather than standardized research settings; this heterogeneity may have attenuated performance relative to a controlled imaging protocol. Diagnostic accuracy varies with cohort size, as the leave-one-out design provides proportionally larger gallery support for larger cohorts; however, the absence of a consistent relationship between cohort size and accuracy suggests facial phenotype distinctiveness as the principal performance driver. Furthermore, GestaltMatcher accuracy can be affected by confounders such as age and ancestry and reduced in individuals outside of the represented age range and ancestries in GMDB. Recently, GMDB has been enriched with individuals of non-European ancestry substantially increasing the accuracy in underrepresented populations ^9^. Ongoing projects focus on the integration of multiple images per patient and family data to further improve GestaltMatcher’s accuracy. Gestalt score thresholds were derived and evaluated in the same dataset and require external validation as additional cases accrue. HPO annotation quality varies across GMDB contributors, potentially affecting phenotype-driven analyses. Prospective validation in unselected cohorts is required before clinical implementation.

Diagnostic delay in syndromic IEI remains an important clinical problem in many patients despite advances in Whole exome and whole genome sequencing and AI-assisted data integration ^10–12^. An exclusive focus on infection-centered warning signs would miss up to one quarter of all IEI diagnoses ^13^. Syndromic features as the initial disease manifestation are only reported in approximately 12% of patients. Sequencing results require weeks to months and may be inconclusive as 44.1% of variants across the 22 disorder-associated genes in ClinVar are classified as variants of uncertain significance, or VUS (Supplementary Appendix). A VUS is neither a diagnosis nor an all-clear: it leaves the clinician without an actionable recommendation and reports typically default to re-evaluation after a fixed interval in the hope that an additional case or new evidence will later resolve the classification. For patients carrying VUS, functional studies to prove or discard VUS pathogenicity are rarely available within a clinically actionable timeframe ^14^. GestaltMatcher addresses this gap as a biologically orthogonal, non-invasive, point-of-care tool: it generates a ranked list of phenotypically similar disorders to guide targeted molecular investigation and achieves likelihood ratios meeting ACMG/AMP criteria for moderate or strong pathogenicity evidence in the majority of disorders studied ^5^. This logic extends to deep intronic and missense variants in functionally uncharacterized domains, where a strong phenotypic match may shift VUS classification toward likely pathogenic without definitive functional data; conversely, a poor phenotypic match may prompt diagnostic reconsideration.

GestaltDM-generated synthetic portraits support clinician training by conveying a disorder’s gestalt as a single representative image and may project phenotypes across ancestries by learning facial style independently of identity.

Facial phenotyping by a standard frontal photograph is a non-invasive point-of-care tool, generating a ranked list of phenotypically similar disorders within seconds and has the potential to guide the sequence and focus of subsequent investigations. We thus propose incorporating next generation phenotyping tools like GestaltMatcher at the initial evaluation of any child or adolescent with suspected syndromic IEI alongside or before genomic sequencing. This may accelerate diagnosis, shorten the diagnostic odyssey, and strengthen variant interpretation. As syndromic IEI cases are progressively incorporated into GestaltMatcher training, diagnostic accuracy is expected to improve iteratively; future integration of standardized, high-resolution or three-dimensional facial imaging may further enhance performance. Prospective studies in unselected cohorts are required to validate impact on time-to-diagnosis and clinical outcomes. Facial phenotype analysis thus positions itself as a practical, scalable bridge between clinical observation and molecular diagnosis in a patient population where diagnostic delay carries measurable consequences.

## Data Availability

The GMDB (version 1.1.0) is available to qualified researchers through a controlled access process. Researchers must obtain appropriate ethics approval, submit a research proposal via GestaltMatcher database and sign a data use agreement ensuring compliance with the General Data Protection Regulation. Requests are evaluated by the GMDB Advisory Board. Because the dataset contains sensitive clinical information and facial images that may permit identification of individuals with rare genetic disorders, it cannot be made publicly available. Patient identifiers, variants and sources for all cases are provided in Supplementary Tables 1 to 22.

https://db.gestaltmatcher.org

https://www.ncbi.nlm.nih.gov/clinvar/

## Data and Code Availability, Versioning of software

Details are given in the Supplementary Appendix. All versioning of software used throughout these analyses are included in the provided Zenodo code release.

## Acknowledgements

The authors thank the patients and their families who participated in this study. The authors also thank the GMDB team and Andrea Groth (HKK) for their invaluable help in the preparation of the manuscript. We thank Prof. Christian Hoffmann, M.D. (Infektionsmedizinisches Centrum Hamburg, Hamburg, Germany) and Prof. Deborah Ford (MRC Clinical Trials Unit at University College London, London, UK) for critical reading of the manuscript. Prof. Pablo Rojo, M.D., Ph.D. (Pediatric Infectious Diseases Unit, Hospital Universitario 12 de Octubre, and Universidad Complutense de Madrid, Madrid, Spain), Dr. Jacques G. Rivière, M.D. and Prof. Pere Soler (both Hospital Universitari Vall d’Hebron (HUVH)) and Olaf Neth M.D. (Hospital Infantil Universitario Virgen del Rocío, Sevilla) for facilitating contact with clinical geneticists and collaborating centers.

V.G.P. is a member of the European Reference Network for Rare Malformation Syndromes, Intellectual and Other Neurodevelopmental Disorders (ERN-ITHACA).

## Contributors

TN and PK conceived and designed the study in consultation with the other authors. AA coordinated the assembly of the study cohorts. AA, AH, HK and MAB analysed the data. AVR and AK generated the figures. AK conducted the literature search. AA, TN, PK, KB, AH and HK interpreted the results and drafted the original manuscript. AA, SvH, CS, MF, PB, PO, SM, BZ, AMC, IVP, ET, IB, VC, IF, NE, FS, GS, TC, BF, PMB, PE, AP, AD, NN, MCR, LV, MW, GD, CP, VGP, MA, SC, SW, AP, KU, TK contributed to patient recruitment and investigation. All authors had full access to all the data in the study and had final responsibility for the decision to submit for publication.

