## Supplementary data for "AI facial phenotyping informs variant classification in syndromic inborn errors of immunity"

Tim Niehues ([tim.niehues@helios-gesundheit.de](mailto:tim.niehues@helios-gesundheit.de))

**Table of contents**

1. Supplementary Methods
2. Supplementary Results
3. Supplementary Tables S1 to S5
4. Supplementary Patient and variant lists (Tables S6-S27)
5. Supplementary Figures with legends
6. Supplementary References

### 1. Supplementary Methods

#### Inclusion criteria

#### All combined IDs with associated or syndromic features corresponding to table2 in the IUIS paper (REF) were included ^1^. To identify those, we searched the column “associated features” for descriptors of facial dysmorphism, specifically #face, #facial, #dysmorphism, #head, #microcephaly. We considered syndromes for which at least seven individuals with frontal portraits were included in the GestaltMatcher database (GMDB, REF).

#### Study design and patient cohort

#### In total, 606 patients with diagnosed inborn error of immunity (IEI) were included in the study cohort. In those with complete data, median age was 6 years (range 0.1–67.0) and patients were predominantly of European/Caucasian ancestry (61.6% of patients with available data). Demographic details are shown in Table S1

#### GestaltMatcher algorithm and database

#### GestaltMatcher is an extension of DeepGestalt ^2^ ^3^. Unlike DeepGestalt, which requires training examples of a specific disorder, GestaltMatcher can recognize disorders with few or no training examples by using a Clinical Face Phenotype Space (CFPS). In the latest version, GestaltMatcher-Arc, three complementary trained models with four test-time augmentations are used resulting in the embedding of each patient photograph as twelve 512-dimensional vectors in the CFPS ^4^. Phenotypic similarity is quantified using cosine distance in the CFPS, where lower distance indicates higher similarity.

#### The GestaltMatcher Database (GMDB) serves as the reference dataset for GM, used for training and performance evaluation. It comprises frontal facial photographs with confirmed diagnoses and clinical information standardized using Human Phenotype Ontology (HPO) terms. The GMDB is available to the medical and academic community following an approval process ensuring data privacy and ethical compliance. Ethics committee’s approval for this work was obtained from the institutional review board IRB of University Hospital Bonn (Lfd. No. 386/17).

**Adaption of GestaltMatcher for IEI recognition**

For this study, we retrained GestaltMatcher on GMDB v1.1.0 excluding all 22 IEI disorders in our test set from the training data, as well as all patients with related diagnoses (e.g., IMD33 and its synonyms) and other IEI disorders. The final non-IEI GMDB gallery set comprised 8,037 photographs from 6,039 individuals representing 253 disorders, while the test set comprised 606 photographs from 606 individuals across the 22 IEI disorders. We created a dynamically adjusted IEI gallery set using leave-one-out iteration per disorder. To illustrate how this affects interpretation: for 22q11.2 deletion syndrome (n=97), each test image was evaluated against 96 gallery images of the same disorder and 8,037 gallery images from GMDB providing a rich reference set that captures substantial phenotypic variability. By contrast, for IMAGE-I syndrome (n=11) or Clericuzio-type poikiloderma with neutropenia (n=11), each test image was evaluated against only 10 gallery images of the same disorder but the same number of GMDB gallery images. Consequently, a single atypical presentation can disproportionately affect performance in small cohorts. This structural asymmetry must be considered when comparing accuracy across disorders: lower performance in small-cohort disorders does not necessarily reflect a weaker facial gestalt signal. It may simply reflect a harder matching task with fewer reference cases.

**Top-N performance metrics**

GestaltMatcher performance was primarily assessed using Top-N accuracy and median rank. For each test image, cosine distances to all gallery images were calculated and grouped by disorder, taking the minimum cosine distance per disorder (defined as the Gestalt score to the disorder) to create a ranked list. Top-N accuracy indicates the percentage of cases where the correct disorder appears within the first N positions of this ranked list. Median rank reports the median position where the correct disorder appears across all test cases.

**Intra-cohort analysis of IEI phenotypes compared to all available dysmorphic monogenic phenotypes**

To assess whether individuals within each of the 22 syndromic IEI disorders share a common facial phenotype distinguishable from a randomly selected genetic disorder, we compared mean pairwise cosine distances within each IEI disorder against a distribution among control cases with different disorders. For the latter, we randomly drew 40 individuals from the GMDB that have not been used in GestaltMatcher training. Using a linear regression model, we then compared the pairwise distances within each IEI disorder to those within the GMDB control cohort. A p-value of less than 0.05 was considered significant.

**Inter-disorder facial similarity analysis**

To quantify facial similarity between pairs of IEI disorders (e.g., NBS and LIG4, or Kabuki syndrome 1 and Kabuki syndrome 2), we computed all pairwise cosine distances between patients from the two disorders and reported the mean pairwise distance, where smaller values indicate greater facial similarity in the CFPS.

### ACMG/AMP Bayesian framework: adaptation for facial phenotype evidence

A statistical framework for potential future use of facial phenotype data as supporting evidence in variant interpretation is needed. Therefore, we adapted the Bayesian ACMG framework by Tavtigian et al. ^5^ to determine whether facial phenotypic matches could achieve statistical thresholds comparable to established ACMG/AMP evidence criteria for genetic variant classification. More specifically, Tavtigian et al. showed that the qualitative ACMG/AMP strength-of-evidence categories correspond to positive likelihood ratios and further translated them into a quantitative point-based system in which evidence points are proportional to the odds of pathogenicity on a logarithmic scale ^6^. A total of at least 9 evidence points lead to a classification as a likely pathogenic variant and a total of at least 13 evidence points to a pathogenic variant. In this framework the evidence levels supporting (+1 point), moderate (+2 points), strong (+4 points) and very strong (+8 points) correspond to positive likelihood ratios (LR+) of LR+≥2.08, LR+≥4.3, LR+≥18.7 and LR+≥350, respectively.

To determine Gestalt score thresholds for ACMG/AMP classification for each syndromic IEI (e.g., NBS), we calculated Gestalt scores for all true cases and for 1,642 previously unseen GMDB images from 1,642 individuals without diagnosed IEI serving as negative controls. Across a grid of thresholds from 0.5 to 1.0, we computed sensitivity (proportion of true cases below threshold) and 1-specificity (proportion of non-cases below threshold), with LR+ calculated as their ratio. To ensure stable estimates, thresholds were restricted to those with at least 10 individuals (either IEI case or GMDB control) below the cutoff. We applied 2,000-fold bootstrapping to generate 95% confidence intervals for LR+ at each threshold (illustrated for NBS in Supplementary Figure 1). The disorder-specific threshold for a given evidence level was defined as the maximum Gestalt score where the lower bound of the 95% confidence interval for LR+ exceeded the Tavtigian LR+ threshold. Disorders failing to achieve this criterion for any Gestalt score threshold were considered unable to reach that evidence level.

#### GestaltDM: generation of synthetic facial phenotype portraits

#### GestaltDM uses Stable Diffusion XL (SDXL) fine-tuned on disorder-specific patient cohorts to generate synthetic photorealistic portraits representing consensus facial phenotypes. Training cohorts comprised patients with CHARGE syndrome (*CHD7)*, Kabuki syndrome 1 (*KMT2D)*, Cohen syndrome (*VPS13B*), 22q11.2 deletion syndrome (*TBX1*), and Nijmegen breakage syndrome (*NBN*). Synthetic portraits serve two purposes: structured reference material for clinician training in phenotype recognition, and potential data augmentation for future GestaltMatcher training iterations in ultra-rare disorders with limited real-world cases.

**Data availability**

The GMDB (v1.1.0) dataset used in this study is available to qualified researchers for the development and evaluation of next-generation phenotyping methods through a controlled-access process. Researchers seeking access must obtain appropriate ethics approval, submit a research proposal via [https://db.gestaltmatcher.org](https://db.gestaltmatcher.org/) or by email to [info@gestaltmatcher.org](mailto:info@gestaltmatcher.org), and sign a data-use agreement that ensures compliance with applicable data protection legislation, including the General Data Protection Regulation (GDPR). Requests are evaluated by the GMDB Advisory Board, subject to applicable legal and ethical requirements. Because the dataset contains sensitive clinical information and facial images that may permit identification of individuals with rare genetic disorders, it cannot be made publicly available.

**Code availability** **and versioning**

The code used for this study is publicly available through Zenodo at (DOI and link provided on acceptance). It consists of an extension of the GestaltMatcher-Arc (<https://github.com/igsb/GestaltMatcher-Arc/tree/wacv2023>)^7^, updated to a more recent version. Further, it includes code and instructions for the ACMG evidence levels ^5^and pairwise distance analyses. Lastly, it includes snippets from the T-NAMSE ^8^ repository (<https://github.com/ahujameg/visualiser/blob/master/plot_visualisation>) for the Venn diagram and UMAP related to HPO terms in IEIs. All versioning of software used throughout these analyses are included in the provided Zenodo code release.

### 2. Supplementary Results

**Facial phenotype evidence strength across pathophysiological categories**

The following section provides disorder-level detail supplementing the summary presented in the main manuscript Results. Performance metrics for all 22 disorders are reported in Supplementary Tables S4 (evidence thresholds) and S5 (Top-N accuracy). The percentage of patients within each disorder achieving Top-1 and Top-10 accuracy and strong diagnostic evidence (LR+ ≥18.7, corresponding to strong pathogenicity support under ACMG/AMP criteria) varied markedly across pathophysiological categories (Table 2 and Table S3, S4).

**DNA repair and polymerase defects**

IMAGE-I syndrome (*POLE*) and Nijmegen breakage syndrome (*NBN*) achieved the highest proportions of strong diagnostic evidence (82.7% and 83.5% of patients, respectively) and the highest Top-10 accuracy of all disorders (81.8% and 93.3%). The stereotyped craniofacial features of these disorders, particularly severe microcephaly, proportionate growth retardation, and characteristic facial proportions produce highly coherent facial gestalts. LIG4 syndrome, Bloom syndrome, and Rothmund-Thomson syndrome achieved strong evidence in 45.5%, 46.9%, and 33.3% of patients, with Top-10 accuracy of 62.5%, 63.2%, and 68.8%, respectively. Ataxia-telangiectasia (*ATM*) did not achieve a statistically validated strong-evidence threshold; Top-1 and Top-10 accuracy were 5.6% and 50.0%, consistent with greater phenotypic heterogeneity and partial facial overlap with other DNA repair disorders.

**RNA processing defects**

MOPD1 and Roifman syndrome are both caused by pathogenic variants in *RNU4ATAC* but were differentially recognized: 76.8% of MOPD1 patients achieved strong evidence, with a Top-10 accuracy of 85.7% and median rank of 2.0; no statistically significant strong-evidence threshold was identified for Roifman syndrome (Top-10 accuracy 53.8%, median rank 8.5). This difference reflects distinct facial phenotypic consequences of different variant positions within the same non-coding RNA gene. The limited applicability of in silico prediction tools to *RNU4ATAC* arises because these algorithms are trained primarily on protein-coding sequences and cannot adequately model pathogenicity in small non-coding RNAs; annotation discrepancies between Ensembl and RefSeq further complicate cross-database variant comparison. Clericuzio syndrome (*USB1*) and Trichohepatoenteric syndrome (*SKIC2/SKIC3*) did not reach a statistically significant strong-evidence threshold; Top-10 accuracy was 45.5% and 42.9%, respectively.

**Chromatin modification and transcriptional regulation**

Kabuki syndrome 1 (*KMT2D*) and Kabuki syndrome 2 (*KDM6A*) exemplify locus heterogeneity: the same clinical syndrome arising from pathogenic variants in two distinct genes. The high inter-cohort facial similarity between these two disorders partially constrains disorder-specific discrimination and accounts for the lower strong-evidence rate of Kabuki syndrome 2 (42.8%) relative to Kabuki syndrome 1 (66.6%); Top-10 accuracy was 84.0% and 76.7%, respectively. Wiedemann-Steiner syndrome (*KMT2A*) achieved strong evidence in 34.8% of patients, with a Top-10 accuracy of 90.3%. IMD49 achieved strong evidence in 25.1% of patients and a Top-10 accuracy of 60.7%, consistent with a recognizable craniofacial signature despite its rarity. CHARGE syndrome (*CHD7*) and HIES1 (*STAT3*) did not achieve strong evidence thresholds; Top-10 accuracy was 50.0% and 55.2%, reflecting high within-disorder phenotypic heterogeneity and pleiotropic facial expressivity. 22q11.2 deletion syndrome (*TBX1*) did not achieve a strong-evidence threshold; Top-10 accuracy was 77.3% with a median rank of 4.0.

**Vesicular transport and cell signaling**

Cohen syndrome (*VPS13B*) achieved the highest strong-evidence rate in this category (55.9% of patients) and a Top-10 accuracy of 61.9%, consistent with its characteristic almond-shaped eyes, short philtrum, and microcephaly. Van Maldergem syndrome and Hennekam lymphangiectasia–lymphedema syndrome 2 (*FAT4*) reached strong evidence in 51.5% of patients (Top-10 accuracy 66.7%). Impairment of the cadherin receptor–ligand axis affects both neural crest cell migration and lymphatic development, producing a distinctive but variable craniofacial phenotype. IMD33 (*IKBKG*; n=7) and Vici syndrome (*EPG5*; n=7) did not reach statistically significant strong-evidence thresholds; Top-10 accuracy was 57.1% and 42.9%, respectively.

**Mitochondrial dysfunction**

Barth syndrome (*TAZ*; n=7) reached strong evidence in 40.0% of patients. Top-1 accuracy was 0.0% and Top-10 accuracy 57.1% with a median rank of 4.0, reflecting the small cohort size and the characteristic but variably expressed facial phenotype of this X-linked mitochondrial disorder.

#### Phenotypic overlap between neurodevelopmental and immune system features

#### Of 212 total cases with at least one neurodevelopmental or immune system related HPO term, 57 carried annotations in both categories, 71 were annotated exclusively with immune system terms, and 84 exclusively with neurodevelopmental terms (reflecting incomplete HPO annotation by contributors rather than absence of immune dysfunction, as all included patients carry confirmed molecular diagnoses of IEI).UMAP projection demonstrated partial separation between neurodevelopmental-only and immune-only cases, with overlap cases distributed across the phenotypic space (Supplemental Figure 2).

3. **Supplementary Tables S1 to S5**

**Table S1. Demographic and clinical characteristics of the study cohort.**

| **Characteristic** | **Overall (N=606)** |
| --- | --- |
| **Age – yr** | |
| Mean ±SD | 10.10 ±11.40 |
| Median (range) | 6.00 (0.08–67.0) |
| Missing data – no. (%)* | 273 (45.0) |
| **Sex – no. (%)** | |
| Male | 270 (44.6) |
| Female | 213 (35.1) |
| Missing data – no. (%) | 123 (20.3) |
| **Ancestry – no. (%)†** | |
| European/Caucasian | 237 (62.4) |
| Asian | 82 (21.6) |
| African | 28 (7.4) |
| Latin American/Hispanic | 24 (6.3) |
| Other or mixed | 9 (2.4) |
| Missing data – no. (%) | 226 (37.3%) † |

* Age was available for 333 of 606 patients (55.0%); the high proportion of missing data reflects the retrospective, literature-based recruitment strategy in which individual-level age data were frequently unavailable for image-repository cases.

† Ancestry data are partially complete in the provided dataset (380 of 606 patients with ancestry data covering 19 raw categories; remaining categories not yet provided). The 19 raw categories listed were collapsed into five broad groups: European/Caucasian (includes Caucasian, Caucasian/European, European, European-Eastern); Asian (includes Arab, Asian, Asian-East, Asian-South/Indian, Asian-West/Middle Eastern); African (includes African, African-North, African-Sub-Saharan); Latin American/Hispanic; Other or mixed (includes all mixed-ancestry and unclassifiable entries). The missing data count and percentage will be updated once the complete ancestry dataset is available. Male-to-female ratio was 1.27 among patients with known sex (n=483).

**Table S2. ClinVar variant classification across the 21 IEI-Associated Genes (Number of variants).**

| **Disorder (Gene)** | **Benign** | **Likely benign** | **VUS** | **Likely pathogenic** | **Pathogenic** | **Total** | **VUS — %** |
| --- | --- | --- | --- | --- | --- | --- | --- |
| ***DNA repair and polymerase defects*** | | | | | | | |
| IMAGE-I syndrome (*POLE*) | 389 | 3830 | 5238 | 132 | 385 | 9974 | 52 |
| Nijmegen breakage syndrome (*NBN*) | 125 | 1033 | 1811 | 303 | 397 | 3669 | 49 |
| LIG4 syndrome (*LIG4*) | 30 | 256 | 364 | 27 | 202 | 879 | 41 |
| Bloom syndrome (*RECQL3*) | 93 | 1484 | 2579 | 241 | 466 | 4863 | 53 |
| Rothmund-Thomson syndrome  (*RECQL4*) | 120 | 1850 | 2976 | 111 | 378 | 5435 | 55 |
| Louis-Bar syndrome (*ATM*) | 1988 | 5193 | 8419 | 1358 | 3381 | 20 339 | 41 |
| ***Spliceosome dysfunction*** | | | | | | | |
| RNU4ATAC-opathy (*RNU4ATAC*)* | 9 | 18 | 181 | 20 | 37 | 265 | 68 |
| Clericuzio syndrome (*USB1*) | 24 | 168 | 262 | 11 | 38 | 465 | 56 |
| Trichohepatoenteric syndrome 2 (*SKIC2*) | 45 | 609 | 411 | 52 | 110 | 1227 | 34 |
| Trichohepatoenteric syndrome 1 (*SKIC3*) | 70 | 818 | 493 | 70 | 153 | 1604 | 31 |
| ***Chromatin modification and transcriptional regulation*** | | | | | | | |
| Kabuki syndrome 1 (*KMT2D*) | 1041 | 2095 | 2224 | 319 | 758 | 6437 | 35 |
| Kabuki syndrome 2 (*KDM6A*) | 148 | 350 | 558 | 68 | 260 | 1384 | 40 |
| CHARGE syndrome (*CHD7*) | 348 | 1162 | 1483 | 203 | 667 | 3863 | 38 |
| IMD49 (*BCL11B*) | 46 | 332 | 372 | 28 | 60 | 838 | 44 |
| HIES1 (*STAT3*) | 106 | 311 | 312 | 55 | 61 | 845 | 37 |
| 22q11.2 deletion syndrome (*TBX1*)† | 60 | 410 | 569 | 29 | 408 | 1476 | 39 |
| Wiedemann-Steiner syndrome (*KMT2A*) | 165 | 1157 | 1798 | 176 | 413 | 3709 | 48 |

| ***Vesicular transport and cell signaling*** | | | | | | | |
| --- | --- | --- | --- | --- | --- | --- | --- |
| Cohen syndrome (*VPS13B*) | 196 | 2631 | 2482 | 476 | 788 | 6573 | 38 |
| IMD33 (*IKBKG*) | 19 | 31 | 92 | 30 | 272 | 444 | 21 |
| HKLLS2/VMLDS2 (*FAT4*)‡ | 157 | 1144 | 1865 | 22 | 65 | 3253 | 57 |
| Vici syndrome (*EPG5*) | 169 | 1258 | 1046 | 73 | 228 | 2774 | 38 |
| ***Mitochondrial dysfunction*** | | | | | | | |
| Barth syndrome (*TAZ*) | 21 | 219 | 233 | 62 | 287 | 822 | 28 |

ClinVar data was accessed on July 9th, 2026. VUS denotes variant of uncertain significance; IEI, inborn errors of immunity; IMD49, immunodeficiency 49; IMD33, immunodeficiency 33; HIES1, hyper-IgE syndrome type 1; MOPD1, microcephalic osteodysplastic primordial dwarfism type I; HKLLS2, Hennekam lymphangiectasia–lymphedema syndrome 2; VMLDS2, Van Maldergem syndrome 2.

* Both MOPD1 and Roifman syndrome are caused by pathogenic variants in RNU4ATAC; the VUS proportion reflects the combined variant dataset for this gene.

† VUS count reflects single-nucleotide variants in TBX1 annotated in ClinVar and does not capture copy-number variants, which are the predominant cause of 22q11.2 deletion syndrome.

‡ FAT4 variants cause two allelic conditions (HKLLS2 and VMLDS2) that were combined in this analysis.

**Table S3 Proportion of patients achieving diagnostic evidence thresholds by facial phenotype analysis.**

| **Disorder** | **Supporting threshold** | **Disorder (%)** | **GMDB (%)** | **Moderate threshold** | **Disorder (%)** | **GMDB (%)** | **Strong threshold** | **Disorder (%)** | **GMDB (%)** |
| --- | --- | --- | --- | --- | --- | --- | --- | --- | --- |
| ***DNA repair and polymerase defects*** | | | | | | | | | |
| IMAGE-I syndrome | 0.86 | 7.0 | 25.3 | 0.81 | 9.2 | 12.1 | 0.74 | 82.7 | 2.2 |
| Nijmegen breakage syndrome | 0.84 | 3.4 | 27.4 | 0.79 | 12.6 | 14.3 | 0.72 | 83.5 | 2.9 |
| LIG4 syndrome | 0.81 | 9.0 | 15.1 | 0.77 | 16.8 | 8.8 | 0.7 | 45.5 | 1.4 |
| Bloom syndrome | 0.83 | 9.9 | 20.1 | 0.79 | 29.5 | 11.7 | 0.71 | 46.9 | 1.4 |
| Rothmund-Thomson syndrome | 0.85 | 7.9 | 24.5 | 0.8 | 58.0 | 17.5 | 0.68 | 33.3 | 0.8 |
| Ataxia-telangiectasia | 0.85 | 24.1 | 27.6 | 0.8 | 67.9 | 12.3 | — | — | — |
| ***Spliceosome dysfunction*** | | | | | | | | | |
| MOPD1 | 0.82 | 3.9 | 23.7 | 0.78 | 18.5 | 17.1 | 0.7 | 76.8 | 2.9 |
| Roifman syndrome | 0.8 | 51.2 | 26.4 | 0.7 | 19.5 | 1.4 | — | — | — |
| Clericuzio syndrome | 0.86 | 10.1 | 24.0 | 0.82 | 86.9 | 18.4 | — | — | — |
| Trichohepatoenteric syndrome | 0.86 | 33.5 | 37.0 | 0.77 | 62.6 | 6.1 |  |  |  |
| ***Chromatin modification and transcriptional regulation*** | | | | | | | | | |
| Kabuki syndrome 1 | 0.78 | 7.2 | 20.8 | 0.74 | 18.0 | 12.9 | 0.68 | 66.6 | 2.5 |
| Wiedemann-Steiner syndrome | 0.79 | 5.6 | 21.1 | 0.75 | 56.3 | 17.8 | 0.65 | 34.8 | 1.2 |
| Kabuki syndrome 2 | 0.82 | 10.7 | 25.6 | 0.77 | 42.6 | 14.4 | 0.69 | 42.8 | 1.5 |
| CHARGE syndrome | 0.78 | 27.4 | 20.4 | 0.72 | 44.7 | 5.3 | — | — | — |
| IMD49 | 0.81 | 20.6 | 25.5 | 0.76 | 39.8 | 10.5 | 0.65 | 25.1 | 0.5 |
| HIES1 | 0.81 | 16.5 | 15.5 | 0.77 | 51.3 | 6.7 | — | — | — |
| 22q11.2 deletion syndrome | 0.77 | 21.1 | 20.6 | 0.73 | 66.9 | 12.8 | — | — | — |
| ***Vesicular transport and cell signaling*** | | | | | | | | | |
| Cohen syndrome | 0.83 | 12.9 | 25.8 | 0.78 | 26.6 | 12.3 | 0.71 | 55.9 | 1.8 |
| IMD33 | 0.87 | 39.4 | 41.2 | 0.75 | 49.6 | 3.3 | — | — | — |
| HKLLS2/VMLDS2 | 0.8 | 9.3 | 13.1 | 0.76 | 18.1 | 8.4 | 0.7 | 51.5 | 2.1 |
| Vici syndrome | 0.86 | 0.7 | 21.7 | 0.82 | 99.3 | 20.9 | — | — | — |
| ***Mitochondrial dysfunction*** | | | | | | | | | |
| Barth syndrome | 0.85 | 6.3 | 11.7 | 0.82 | 34.3 | 10.8 | 0.73 | 40.0 | 1.0 |

Evidence strength thresholds correspond to ACMG/AMP criteria: supporting (LR+ ≥2.08), moderate (LR+ ≥4.3), strong (LR+ ≥18.7).¹ Disorder (%) denotes the proportion of patients in the disorder cohort with a Gestalt score below the threshold; GMDB (%) denotes the proportion of GestaltMatcher Database control cases below the same threshold. A dash () indicates that no statistically significant threshold was identified. LR+ denotes positive likelihood ratio; GMDB, GestaltMatcher Database; MOPD1, microcephalic osteodysplastic primordial dwarfism type I; IMD49, immunodeficiency 49; HIES1, hyper-IgE syndrome type 1; HKLLS2, Hennekam lymphangiectasia–lymphedema syndrome 2; VMLDS2, Van Maldergem syndrome 2.

1. Tavtigian SV, et al. Modeling the ACMG/AMP variant classification guidelines as a Bayesian classification framework. Genet Med 2018;20(9):1054-1060.

**Table S4. GestaltMatcher Top-N accuracy and median rank across 22 syndromic inborn errors of immunity.**

| **Disorder** | **No.** | **Top-1 accuracy %** | **Top-5 accuracy %** | **Top-10 accuracy %** | **Average Gestalt score** * | **Median rank ^†^** |
| --- | --- | --- | --- | --- | --- | --- |
| ***DNA repair and polymerase defects*** | | | | | | |
| IMAGE-I syndrome (*POLE*) | 11 | 72.7 | 81.8 | 81.8 | 0.648 | 1.0 |
| Nijmegen breakage syndrome (*NBN*) | 30 | 50.0 | 83.3 | 93.3 | 0.644 | 1.5 |
| LIG4 syndrome (*LIG4*) | 16 | 31.3 | 50.0 | 62.5 | 0.702 | 4.0 |
| Bloom syndrome (*RECQL3*) | 19 | 31.6 | 57.9 | 63.2 | 0.718 | 4.0 |
| Rothmund-Thomson syndrome (*RECQL4*) | 16 | 18.8 | 56.3 | 68.8 | 0.697 | 3.0 |
| Ataxia-telangiectasia (*ATM*) | 18 | 5.6 | 16.7 | 50.0 | 0.770 | 10.5 |
| ***RNA processing defects*** | | | | | | |
| MOPD1 (*RNU4ATAC*) | 28 | 46.4 | 78.6 | 85.7 | 0.641 | 2.0 |
| Roifman syndrome (*RNU4ATAC*) | 26 | 11.5 | 42.3 | 53.8 | 0.736 | 8.5 |
| Clericuzio syndrome (*USB1*) | 11 | 27.3 | 45.5 | 45.5 | 0.686 | 16.0 |
| Trichohepatoenteric syndrome (*SKIC2/SKIC3*) ‡ | 7 | 14.3 | 28.6 | 42.9 | 0.736 | 11.0 |
| ***Chromatin modification and transcriptional regulation*** | | | | | | |
| Kabuki syndrome 1 (*KMT2D*) | 75 | 61.3 | 78.7 | 84.0 | 0.648 | 1.0 |
| Wiedemann-Steiner syndrome (*KMT2A*) | 72 | 30.6 | 73.6 | 90.3 | 0.669 | 2.0 |
| Kabuki syndrome 2 (*KDM6A*) | 30 | 33.3 | 60.0 | 76.7 | 0.694 | 3.0 |
| CHARGE syndrome (*CHD7*) | 36 | 8.3 | 44.4 | 50.0 | 0.729 | 10.5 |
| IMD49 (*BCL11B*) | 28 | 32.1 | 42.9 | 60.7 | 0.705 | 7.5 |
| HIES1 (*STAT3*) | 29 | 17.2 | 48.3 | 55.2 | 0.771 | 10.0 |
| 22q11.2 deletion syndrome (*TBX1*) | 97 | 21.6 | 60.8 | 77.3 | 0.704 | 4.0 |
| ***Vesicular transport and cell signaling*** | | | | | | |
| Cohen syndrome (*VPS13B*) | 21 | 38.1 | 61.9 | 61.9 | 0.688 | 2.0 |
| IMD33 (*IKBKG*) | 7 | 28.6 | 57.1 | 57.1 | 0.719 | 5.0 |
| HKLLS2/VMLDS2 (*FAT4*) | 15 | 46.7 | 66.7 | 66.7 | 0.671 | 3.0 |
| Vici syndrome (*EPG5*) | 7 | 0.0 | 0.0 | 42.9 | 0.735 | 15.0 |
| ***Mitochondrial dysfunction*** | | | | | | |
| Barth syndrome (*TAZ*) | 7 | 0.0 | 57.1 | 57.1 | 0.736 | 4.0 |

Top-1, Top-5, and Top-10 accuracy represent the percentage of test cases for which the correct disorder was ranked first, within the top five, or within the top ten by GestaltMatcher, respectively. Under random selection from a gallery of 253 disorders, expected Top-1 accuracy is 0.37%, Top-5 accuracy 1.84%, and Top-10 accuracy 3.68%. MOPD1 denotes microcephalic osteodysplastic primordial dwarfism type I; IMD49, immunodeficiency 49; HIES1, hyper-IgE syndrome type 1; HKLLS2, Hennekam lymphangiectasia–lymphedema syndrome 2; VMLDS2, Van Maldergem syndrome 2.

* Average Gestalt score: indicator of phenotypic similarity (range 0-2; lower values indicate greater similarity), calculated as the average of the cosine distances between each test patient and the most similar patient in the respective cohort.

† Median position of the correct disorder in the ranked prediction list across all test cases for a given disorder.

‡ Trichohepatoenteric syndrome types 1 (TTC37/SKIC3) and 2 (SKIV2L/SKIC2) were combined into a single analytical entity.

### Table S5: Regression coefficient of intra-cohort pairwise distances with GMDB random controls as reference category.

| **Gene** | **Estimate** | **Std. Error** | **t value** | **95% CI** | **p value** |
| --- | --- | --- | --- | --- | --- |
| (Intercept) | 0.961 | 0.003 | 312.30 | (0.955, 0.967) | <0.001 |
| *TAZ* | -0.098 | 0.019 | -5.15 | (-0.135, -0.061) | <0.001 |
| *EPG5* | -0.115 | 0.019 | -6.03 | (-0.152, -0.077) | <0.001 |
| *FAT4* | -0.110 | 0.009 | -12.30 | (-0.128, -0.093) | <0.001 |
| *IKBKG* | -0.103 | 0.019 | -5.43 | (-0.141, -0.066) | <0.001 |
| *VPS13B* | -0.118 | 0.007 | -17.65 | (-0.131, -0.105) | <0.001 |
| *TBX1* | -0.052 | 0.003 | -15.58 | (-0.058, -0.045) | <0.001 |
| *STAT3* | -0.028 | 0.005 | -5.39 | (-0.039, -0.018) | <0.001 |
| *BCL11B* | -0.068 | 0.005 | -12.54 | (-0.078, -0.057) | <0.001 |
| *CHD7* | -0.047 | 0.005 | -10.30 | (-0.056, -0.038) | <0.001 |
| *KDM6A* | -0.092 | 0.005 | -17.88 | (-0.102, -0.082) | <0.001 |
| *KMT2A* | -0.087 | 0.004 | -24.77 | (-0.094, -0.08) | <0.001 |
| *KMT2D* | -0.091 | 0.003 | -26.26 | (-0.098, -0.085) | <0.001 |
| *SKIC2-3* | -0.101 | 0.019 | -5.33 | (-0.139, -0.064) | <0.001 |
| *USB1* | -0.081 | 0.012 | -6.69 | (-0.105, -0.057) | <0.001 |
| *RNU4ATAC-R* | -0.031 | 0.006 | -5.52 | (-0.043, -0.02) | <0.001 |
| *RNU4ATAC-M* | -0.111 | 0.005 | -20.61 | (-0.122, -0.101) | <0.001 |
| *ATM* | -0.040 | 0.007 | -5.52 | (-0.054, -0.026) | <0.001 |
| *RECQL4* | -0.127 | 0.008 | -15.08 | (-0.144, -0.111) | <0.001 |
| *RECQL3* | -0.083 | 0.007 | -11.39 | (-0.097, -0.068) | <0.001 |
| *LIG4* | -0.098 | 0.008 | -11.67 | (-0.115, -0.082) | <0.001 |
| *NBN* | -0.128 | 0.005 | -24.95 | (-0.138, -0.118) | <0.001 |
| *POLE* | -0.194 | 0.012 | -16.17 | (-0.217, -0.17) | <0.001 |

4. **Supplementary Patient and Variant Lists (Tables S6-S27)**

The following tables list GestaltMatcher Database (GMDB) Patient IDs, Photo IDs, HGVS variant nomenclature, and source publications (PubMed identifier (PMID), digital object identifier (DOI), or contributing submitter) for each of the 22 disorders. Variants are reported in accordance with HGVS nomenclature guidelines N/A denotes that HGVS nomenclature was not available in the source publication. For 22q11.2 deletion syndrome (Table S18), the causative variant is a chromosomal microdeletion; HGVS sequence variant notation is not applicable. HGVS, Human Genome Variation Society.

**Table S6. IMAGE-I Syndrome (OMIM 618336)**

| **Patient ID** | **Photo ID** | **HGVS Nomenclature** | **Source (PMID, DOI, Submitter)** |
| --- | --- | --- | --- |
| 1243–1244 | 1633–1634 | N/A | 30503519 |
| 1246–1253 | 1637–1644 |  |  |
| 12718 | 22151 | NM_006231.3(*POLE*):c.711_713del p.(Lys237_Ile238delinsAsn); c.1226+234G>A p.(?) | 35534205 |
| 12722 | 22153 | NM_006231.3(*POLE*):c.2593T>G p.(Trp865Gly); c.1226+234G>A p.(?) | 35534205 |

**Table S7. Nijmegen Breakage Syndrome (OMIM 251260)**

| **Patient ID** | **Photo ID** | **HGVS Nomenclature** | **Source (PMID, DOI, Submitter)** |
| --- | --- | --- | --- |
| 1793 | 2381 | NM_002485.4(*NBN*):c.657_661del p.(Lys219Asnfs*16) | 10852373 |
| 1796 | 2389 | NM_002485.4(*NBN*):c.657_661del p.(Lys219Asnfs*16) | 12123493 |
| 1807 | 2409 | NM_002485.5(*NBN*):c.1089C>A p.(Tyr363*) | 15451479 |
| 3118 | 4321 | N/A | 22373003 |
| 3129 | 4330 | NM_002485.4(*NBN*):c.657_661del p.(Lys219Asnfs*16) | 17103455 |
| 3132 | 4335 | N/A | 2786340 |
| 3133 | 4336 | NM_002485.4(*NBN*):c.657_661del p.(Lys219Asnfs*16); c.1142del p.(Pro381fs) | 12621246 |
| 3134 | 4337 | N/A | 31537806 |
| 3135 | 4339 | NM_002485.4(*NBN*):c.657_661del p.(Lys219Asnfs*16); NM_002485.5(*NBN*):c.681del p.(Phe227Leufs*4) | 11953735 |
| 3136 | 4340 | N/A | 11134242 |
| 4010–4012 | 5580–5582 | NM_002485.5(*NBN*):c.657_661del p.(Lys219Asnfs*16) | 15033202 |
| 12061 | 20513 | N/A | 10799436 |
| 12062 | 20515 | N/A | 15279809 |
| 12066–12069 | 20520,20522,20524,20526 | N/A | 7545870 |
| 12099–12100 | 20587–20589 | N/A | 10.1016/B978-0-12-816768-7.00010-7 |
| 14717–14722 | 26967–26973 | N/A | 10.1007/978-1-4614-8678-7_161 |
| 14740–14742 | 27014–27016 | NM_002485.5(*NBN*):c.657_661del p.(Lys219Asnfs*16) | 33488600 |

**Table S8. LIG4 Syndrome (OMIM 606593)**

| **Patient ID** | **Photo ID** | **HGVS Nomenclature** | **Source (PMID, DOI, Submitter)** |
| --- | --- | --- | --- |
| 1816 | 2422 | NM_002312.3(*LIG4*):c.2440C>T p.(Arg814*) | 16088910 |
| 5855 | 8846 | N/A | 26774591 |
| 10638 | 17733 | NM_002312.3(*LIG4*):c.2440C>T p.(Arg814*); NM_002312.3(*LIG4*):c.1271_1275del p.(Lys424Argfs*20) | 24123394 |
| 10639 | 17734 | NM_002312.3(*LIG4*):c.2440C>T p.(Arg814*); NM_002312.3(*LIG4*):c.2094C>G p.(Tyr698X) | 24123394 |
| 10640 | 17737 | NM_002312.3(*LIG4*):c.2440C>T p.(Arg814*); NM_002312.3(*LIG4*):c.2386_2389dupATTG p.(Ala797Aspfs*3) | 24123394 |
| 10641 | 17738 | NM_002312.3(*LIG4*):c.2440C>T p.(Arg814*); NM_002312.3(*LIG4*):c.1271_1275del p.(Lys424Argfs*20) | 24123394 |
| 10642 | 17739 | NM_002312.3(*LIG4*):c.2440C>T p.(Arg814*); NM_002312.3(*LIG4*):c.1271_1275del p.(Lys424Argfs*20) | 24123394 |
| 10643 | 17740 | NM_002312.3(*LIG4*):c.2440C>T p.(Arg814*); NM_002312.3(*LIG4*):c.1246_1250dupGATGC p.(Leu418Metfs*3) | 24123394 |
| 10644 | 17741 | NM_002312.3(*LIG4*):c.2440C>T p.(Arg814*); NM_002312.3(*LIG4*):c.1271_1275del p.(Lys424Argfs*20) | 24123394 |
| 10645 | 17742 | NM_002312.3(*LIG4*):c.613delT p.(Ser205Leufs*29); NM_002312.3(*LIG4*):c.1904delA p.(Lys635Argfs*10) | 24123394 |
| 10646 | 17743 | N/A | 17224058 |
| 10878 | 18133 | NM_002312.3(*LIG4*):c.2440C>T p.(Arg814*); NM_002312.3(*LIG4*):c.613delT p.(Ser205Leufs*29) | 24892279 |
| 14657 | 26780 | NM_206937.2(*LIG4*):c.833G>A p.(Arg278His) | 15279811 |
| 14680 | 26855 | NM_206937.2(*LIG4*):c.1312T>C p.(Tyr438His) | 27855655 |
| 14682 | 26860 | NM_206937.2(*LIG4*):c.833G>A p.(Arg278His); NM_206937.2(*LIG4*):c.1271_1275del p.(Lys424Argfs*20) | 30719430 |
| 14683 | 26861 | NM_206937.1(*LIG4*):c.1271_1275delAAAGA p.(Lys424Argfs*20); NM_206937.1(*LIG4*):c.745A>G p.(Met249Val) | 30719430 |

**Table S9. Bloom Syndrome (OMIM 210900)**

| **Patient ID** | **Photo ID** | **HGVS Nomenclature** | **Source (PMID, DOI, Submitter)** |
| --- | --- | --- | --- |
| 436 | 548 | N/A | 28232778 |
| 438 | 549 | NM_000057.4(*RECQL3*):c.2603C>T p.(Pro868Leu); NM_000057.4(*RECQL3*):c.3961G>A p.(Val1321Ile) | 26919505 |
| 439 | 12077 | NM_000057.4(*RECQL3*):c.2207_2212delinsTAGATTC p.(Tyr736fs); NM_000057.4(*RECQL3*):c.3681delA p.(Lys1227Asnfs*52) | 29056561 |
| 12205 | 20780 | NM_000057.4(*RECQL3*):c.1642C>T p.(Gln548*); NM_000057.4(*RECQL3*):c.2207_2212delinsTAGATTC p.(Tyr736fs) | 33219493 |
| 12213 | 20797 | N/A | 10.4103/ijdvl.IJDVL_787_16 |
| 12231 | 20850 | N/A | 4174475 |
| 12232 | 20852 | N/A | 10.1007/s001120050533 |
| 12235 | 20856 | N/A | 20537070 |
| 12244–12245 | 20871, 20873 | N/A | 3655026 |
| 12246 | 20874 | N/A | 15804305 |
| 12247 | 20875 | N/A | 30410776 |
| 12248 | 20876 | N/A | 14977768 |
| 12257 | 20889 | N/A | 11095195 |
| 12258 | 20891 | NM_000057.4(*RECQL3*):c.1933C>T p.(Gln645*) | 32996068 |
| 12320 | 21013 | N/A | 1248822 |
| 13495 | 24032 | N/A | 21337117 |
| 13826 | 24800 | N/A | 5770175 |
| 13830 | 24812 | N/A | 5770175 |

**Table S10. MOPD1 (OMIM 210710)**

| **Patient ID** | **Photo ID** | **HGVS Nomenclature** | **Source (PMID, DOI, Submitter)** |
| --- | --- | --- | --- |
| 5687–5689 | 8559,8561,8563 | N/A | 27040866 |
| 10568 | 17606 | N/A | 36795902 |
| 12562 | 21690 | NR_023343.3(*RNU4ATAC*):n.51G>A | 21815888 |
| 12569 | 21698 | NR_023343.3(*RNU4ATAC*):n.55G>A | 21815888 |
| 12571 | 21705 | NR_023343.3(*RNU4ATAC*):n.30G>A; NR_023343.3(*RNU4ATAC*):n.111G>A | 21815888 |
| 12567 | 21742 | NR_023343.3(*RNU4ATAC*):n.51G>A | 21815888 |
| 12651 | 21919 | NR_023343.3(*RNU4ATAC*):n.55G>A | 34405953 |
| 12694 | 22080 | NR_023343.3(*RNU4ATAC*):n.108_126del; NR_023343.3(*RNU4ATAC*):n.111G>A | 38837402 |
| 12698 | 22096 | NR_023343.3(*RNU4ATAC*):n.108_126del; NR_023343.3(*RNU4ATAC*):n.111G>A | 38837402 |
| 13704 | 24445 | NR_023343.3(*RNU4ATAC*):n.66G>C; NR_023343.3(*RNU4ATAC*):n.124G>A | 22581640 |
| 13743 | 24549 | NR_023343.3(*RNU4ATAC*):n.5A>C; NR_023343.3(*RNU4ATAC*):n.55G>A | E. Tasdelen |
| 13747 | 24558 | NR_023343.3(*RNU4ATAC*):n.51G>A; NR_023343.3(*RNU4ATAC*):n.51G>A | I. Valenzuela |
| 13775 | 24603 | NR_023343.3(*RNU4ATAC*):n.47T>G; NR_023343.3(*RNU4ATAC*:n.48G>A | I. Borg |
| 13776 | 24604 | NR_023343.3(*RNU4ATAC*):n.55G>A | 21990275 |
| 13777 | 24613 | NR_023343.3(*RNU4ATAC*):n.55G>A | 21990275 |
| 13778 | 24621 | NR_023343.3(*RNU4ATAC*):n.55G>A | 23794361 |
| 13779 | 24627 | NR_023343.3(*RNU4ATAC*):n.51G>A | 23794361 |
| 13783 | 24658 | NR_023343.3(*RNU4ATAC*):n.55G>A; NR_023343.3(*RNU4ATAC*):n.40C>T | 26641461 |
| 13784 | 24662 | NR_023343.3(*RNU4ATAC*):n.40C>T | 26641461 |
| 13822 | 24776 | NR_023343.3(*RNU4ATAC*):n.55G>A | 26419500 |
| 14100–14101 | 25527, 25530 | N/A | 22302400 |
| 14105 | 25544 | N/A | 9475098 |
| 14224 | 25797 | N/A | 2063933 |
| 14835 | 27275 | NR_023343.3(*RNU4ATAC*):n.16G>A; NR_023343.3(*RNU4ATAC*):n.16G>A | V. Cormier-Daire |
| 14836 | 27276 | NR_023343.3(*RNU4ATAC*):n.16G>A; NR_023343.3(*RNU4ATAC*):n.51G>A | V. Cormier-Daire |

**Table S11. Roifman Syndrome (OMIM 616651)**

| **Patient ID** | **Photo ID** | **HGVS Nomenclature** | **Source (PMID, DOI, Submitter)** |
| --- | --- | --- | --- |
| 10571 | 17609 | N/A | 36795902 |
| 11452 | 19322 | NR_023343.3(*RNU4ATAC*):n.13C>T; 2q14.2_q14.3del | C. Speckmann |
| 12060 | 20511 | NR_023343.3(*RNU4ATAC*):n.8C>T; NR_023343.3(*RNU4ATAC*):n.51G>A | 41808109 |
| 13749 | 24563 | NR_023343.3(*RNU4ATAC*):n.8C>T; NR_023343.3(*RNU4ATAC*):n.50G>A | I. Valenzuela |
| 13752 | 24568 | NR_023343.3(*RNU4ATAC*):n.13C>T; NR_023343.3(*RNU4ATAC*):n.17G>C | I. Valenzuela |
| 13754 | 24572 | NR_023343.3(*RNU4ATAC*):n.13C>T; NR_023343.3(*RNU4ATAC*):n.17G>C | I. Valenzuela |
| 13760 | 24585 | NR_023343.3(*RNU4ATAC*):n.16G>A; NR_023343.3(*RNU4ATAC*):n.16G>A | I. Filges |
| 13762 | 24589 | NR_023343.3(*RNU4ATAC*):n.8C>T; NR_023343.3(*RNU4ATAC*):n.48G>A | N. Elenga |
| 13763 | 24590 | NR_023343.3(*RNU4ATAC*):n.8C>T; NR_023343.3(*RNU4ATAC*):n.50G>A | C. F. Suarez |
| 13765 | 24591 | NR_023343.3(*RNU4ATAC*):n.16G>A; NR_023343.3(*RNU4ATAC*):n.16G>A | G. Severi |
| 13766 | 24594 | NR_023343.3(*RNU4ATAC*):n.13C>T; NR_023343.3(*RNU4ATAC*):n.48G>A | T. Carrion-Mera |
| 13767 | 24595 | NR_023343.3(*RNU4ATAC*):n.13C>T; NR_023343.3(*RNU4ATAC*):n.46G>A | B. Fournier |
| 13769 | 24597 | NR_023343.3(*RNU4ATAC*):n.8C>T; NR_023343.3(*RNU4ATAC*):n.37G>A | P. M. Boone |
| 13770 | 24598 | NR_023343.3(*RNU4ATAC*):n.13C>T; NR_023343.3(*RNU4ATAC*):n.51G>A | P. Edery |
| 13773 | 24601 | NR_023343.3(*RNU4ATAC*):n.8C>T; NR_023343.3(*RNU4ATAC*):n.13del | A. Dieux |
| 13786 | 24673 | NR_023343.3(*RNU4ATAC*):n.16G>A; NR_023343.3(*RNU4ATAC*):n.16G>A | N. Noel |
| 13823 | 24785 | N/A | 10.1034/j.1399-0004.2000.570606.x |
| 13942 | 25047 | NR_023343.1(*RNU4ATAC*):n.50G>A; NR_023343.1(*RNU4ATAC*):n.55G>A | 33059947 |
| 14402 | 26234 | NR_023343.3(*RNU4ATAC*):n.17G>A; NR_023343.3(*RNU4ATAC*):n.116A>G | C. Roifman / L. Vong |
| 14837 | 27278 | NR_023343.3(*RNU4ATAC*):n.47T>G; NR_023343.3(*RNU4ATAC*):n.51G>A | M. Willems |
| 14838 | 27279 | NR_023343.3(*RNU4ATAC*):n.16G>A; NR_023343.3(*RNU4ATAC*):n.52dup | G. Dejeans, C. Poggi |
| 14839 | 27280 | NR_023343.3(*RNU4ATAC*):n.8C>T; NR_023343.3(*RNU4ATAC*):n.16_100dup | V. Paul |
| 14840 | 27281 | NR_023343.3(*RNU4ATAC*):n.16G>A; NR_023343.3(*RNU4ATAC*):n.46G>A | M. Accadia |
| 14841 | 27282 | NR_023343.3(*RNU4ATAC*):n.16G>A; NR_023343.3(*RNU4ATAC*):n.46G>A | M. Accadia |
| 14842 | 27283 | NR_023343.3(*RNU4ATAC*):n.13C>T; NR_023343.3(*RNU4ATAC*):n.122T>G | F. Suarez |
| 14843 | 27284 | NR_023343.3(*RNU4ATAC*):n.13C>T; NR_023343.3(*RNU4ATAC*):n.122T>G | F. Suarez |

**Table S12. Clericuzio-Type Poikiloderma with Neutropenia (OMIM 604173)**

| **Patient ID** | **Photo ID** | **HGVS Nomenclature** | **Source (PMID, DOI, Submitter)** |
| --- | --- | --- | --- |
| 443–444 | 554–555 | NM_024598.2(*USB1*):c.531delA p.(His179fs*86) | 25044170 |
| 10838,10894,10895 | 18052,18153,18161 | NM_024598.4(*USB1*):c.504-2A>C p.(?) | 20734427 |
| 12132 | 20669 | N/A | A. Arlt |
| 12259 | 20892 | NM_024598.3(*USB1*):c.326_327del p.(Tyr109Cysfs*65) | 33111394 |
| 12264 | 20897 | NM_024598.4(*USB1*):c.693+1G>T p.(?) | 22269211 |
| 12265 | 20901 | NM_024598.2(*USB1*):c.531delA p.(His179fs*86) | 22269211 |
| 12268 | 20910 | NM_024598.4(*USB1*):c.243G>A p.(Trp81*); c.267T>A p.(Tyr89*) | 21872685 |
| 12269 | 20911 | NM_024598.2(*USB1*):c.531delA p.(His179fs*86) | 26535771 |

**Table S13. Kabuki Syndrome 1 (OMIM 147920)**

| **Patient ID** | **Photo ID** | **HGVS Nomenclature** | **Source (PMID, DOI, Submitter)** |
| --- | --- | --- | --- |
| 312–313 | 401–402 | N/A | 19967352 |
| 314–315 | 403–404 | N/A | 21741276 |
| 724–726, 728–729 | 912–914, 916–917 | N/A | 22126750 |
| 1791,2469,2470 | 2378,3358,3359 | NM_003482.3(*KMT2D*):c.10725G>C p.(Gln3575His) | 27991736 |
| 4799,4801–4803 | 7018,7023–7025 | N/A | 31949313 |
| 4978–4980 | 7344,7347,7350 | N/A | 32083401 |
| 4981 | 7353 | NM_003482.3(*KMT2D*):c.10690C>G p.(Leu3564Val) | 32083401 |
| 5191 | 7762 | N/A | 29907798 |
| 5714 | 8603 | N/A | 27568880 |
| 5943–5945 | 8988,8990,8992 | N/A | 25281733 |
| 6137 | 9378 | N/A | 25338707 |
| 6595 | 10181 | N/A | 24472332 |
| 6748–6749 | 10442,10445 | N/A | 23326255 |
| 6783–6784 | 10532–10533 | N/A | 23131014 |
| 6818 | 10582 | NM_003482.4(*KMT2D*):c.9494del p.(Asp3165Valfs*32) Mosaicism | 22901312 |
| 6819 | 10584 | NM_003482.4(*KMT2D*):c.8463_8475del13 p.(Ala2823Profs*24) Mosaicism | 22901312 |
| 6820–6821 | 10585–10586 | N/A | 22901312 |
| 7273 | 11663 | NM_003482.4(*KMT2D*):c.8845dup p.(Thr2949Asnfs*24) | doi.org/10.60723/7273 |
| 8069 | 12775 | N/A | doi.org/10.60723/8069 |
| 9196 | 14572 | NM_003482.4(*KMT2D*):c.705delA p.(Glu237Serfs*24) | 34232366 |
| 9197 | 14573 | NM_003482.4(*KMT2D*):c.16273G>A p.(Glu5425Lys) | 34232366 |
| 9198 | 14574 | NM_003482.4(*KMT2D*):c.5575delG p.(Asp1859Thrfs*17) | 34232366 |
| 9200 | 14576 | NM_003482.3(*KMT2D*):c.7891C>T p.(Gly2631*) | 34232366 |
| 9201 | 14577 | NM_003482.4(*KMT2D*):c.3161_3171delCGTTGAGTCCC p.(Pro1054Hisfs*10) | 34232366 |
| 9202 | 14578 | NM_003482.4(*KMT2D*):c.13593_13671del p.(Leu4532Serfs*7) | 34232366 |
| 9217 | 14600 | NM_001271192.1(*KMT2D*):c.7524delA p.(Lys2509Argfs34) | 35441024 |
| 9218 | 14603 | N/A | 29914387 |
| 9219 | 14607 | NM_003482.3(*KMT2D*):c.511-2A>T p.(?) | 34675602 |
| 9557 | 15207 | NM_003482.4(*KMT2D*):c.7478dupG p.(Phe2494Valfs*12) | 37296540 |
| 9558 | 15209 | NM_003482.4(*KMT2D*):c.6285dup p.(Lys2096*) | 37296540 |
| 9559 | 15216 | NM_003482.4(*KMT2D*):c.12667C>T p.(Gln4223*) | 37296540 |
| 11226 | 18844 | N/A | doi.org/10.60723/11226 |
| 11436 | 19308 | NM_003482.4(*KMT2D*):c.12964C>T p.(Gln4322*) | doi.org/10.60723/11436 |
| 11437 | 19309 | NM_003482.4(*KMT2D*):c.7061dup p.(Ala2355Cysfs*22) | doi.org/10.60723/11437 |
| 11438 | 19310 | NM_003482.4(*KMT2D*):c.2519del p.(Phe840Hisfs*90) | doi.org/10.60723/11438 |
| 11439 | 19311 | NM_003482.4(*KMT2D*):c.7411C>T p.(Arg2471*) | doi.org/10.60723/11439 |
| 11459 | 19338 | NM_003482.4(*KMT2D*):c.15634G>C p.(Ala5212Pro) | doi.org/10.60723/11459 |
| 11460 | 19339 | NM_003482.4(KMT2D):c.11170C>T p.(Gln3724*) | doi.org/10.60723/11460 |
| 11500 | 19479 | NM_003482.4(*KMT2D*):c.11377C>T p.(Gln3793*) | doi.org/10.60723/11500 |
| 11502 | 19484 | NM_003482.4(*KMT2D*):c.5627_5630delACAG p.(Asp1876Glyfs*38) | doi.org/10.60723/11502 |
| 11503 | 19486 | NM_003482.4(*KMT2D*):c.2398C>T p.(Gln800*) | doi.org/10.60723/11503 |
| 11657 | 19845 | NM_003482.4(*KMT2D*):c.11632C>T p.(Gln3878*) | doi.org/10.60723/11657 |
| 12870 | 22527 | NM_003482.4(*KMT2D*):c.400+1G>T p.(?) | 33314698 |
| 12871 | 22530 | NM_003482.4(*KMT2D*):c.11674C>T p.(Glu3892*) | 33314698 |
| 12872 | 22534 | NM_003482.4(*KMT2D*):c.9931C>T p.(Glu3311*) | 33314698 |
| 12873 | 22535 | NM_003482.4(*KMT2D*):c.15535C>T p.(Arg5179Cys) | 33314698 |
| 12874 | 22537 | NM_003482.4(*KMT2D*):c.10235delT p.(Leu3412Argfs*21) | 33314698 |
| 12875 | 22541 | NM_003482.4(*KMT2D*):c.15781C>T p.(Glu3892*) | 33314698 |
| 12876 | 22544 | NM_003482.4(*KMT2D*):c.15079C>T p.(Arg5027*) | 33314698 |
| 12877 | 22547 | N/A | 33314698 |
| 12879 | 22553 | NM_003482.4(*KMT2D*):c.14878C>T p.(Arg4960*) | 33314698 |
| 12880 | 22554 | NM_003482.4(*KMT2D*):c.1577C>G p.(Ser526*) | 33314698 |
| 12786 | 23137 | N/A | doi.org/10.60723/12786 |
| 13266 | 23767 | NM_003482.3(*KMT2D*):c.11980C>T p.(Gln3994*) | doi.org/10.60723/13266 |
| 14263 | 25896 | N/A | I. Valenzuela |
| 14266 | 25902 | N/A | A. M. Cueto-Gonzalez |
| 11731 | 26014 | N/A | 40301896 |

**Table S14. Kabuki Syndrome 2 (OMIM 300867)**

| **Patient ID** | **Photo ID** | **HGVS Nomenclature** | **Source (PMID, DOI, Submitter)** |
| --- | --- | --- | --- |
| 718–720 | 906–908 | N/A | 22197486 |
| 721 | 909 | NM_021140.2(*KDM6A*):c.3354_3356delTCT p.(Leu1119del) | 23076834 |
| 722–723 | 910–911 | NM_021140.4(*KDM6A*):c.2515_2518del p.(Asn839Valfs*27) | 24664873 |
| 5190,5192 | 7760,7764 | N/A | 29907798 |
| 5545,5566-5570 | 8356,8363,8365,8366,8368,8369 | N/A | 27302555 |
| 5754,6005-6011 | 8670,9111,9113,9115,9117,9119,9121,9123 | N/A | 27028180 |
| 8280 | 13059 | N/A | doi.org/10.60723/8280 |
| 9199 | 14575 | NM_001291415.2(*KDM6A*):c.975-1G>A p.(?) | 34232366 |
| 9203 | 14579 | NM_021140.2(*KDM6A*):c.3715T>G p.(Trp1239Gly) | 36890748 |
| 11116 | 19132 | NM_001291415.2(*KDM6A*):c.3048dup p.(Asn1017Glnfs*14) | doi.org/10.60723/11116 |
| 11520 | 19550 | NM_021140.2(*KDM6A*):c.1555C>T p.(Arg519*) | doi.org/10.60723/11520 |
| 12878 | 22550 | N/A | 33314698 |
| 11517 | 23269 | N/A | doi.org/10.60723/11517 |
| 14265 | 25900 | N/A | doi.org/10.60723/14265 |

**Table S15. CHARGE Syndrome (OMIM 214800)**

| **Patient ID** | **Photo ID** | **HGVS Nomenclature** | **Source (PMID, DOI, Submitter)** |
| --- | --- | --- | --- |
| 1779 | 2340 | NM_017780.3(*CHD7*):c.2501C>T p.(Ser834Phe) | 17661815 |
| 1819 | 2425 | NM_017780.3(*CHD7*):c.3205C>T p.(Arg1069*) | 16400610 |
| 1834 | 2455 | NM_017780.3(*CHD7*):c.6322G>A p.(Gly2108Arg) | 18074359 |
| 2494–2495 | 3410–3411 | NM_017780.3(*CHD7*):c.2501C>T p.(Ser834Phe) | 17661815 |
| 2496 | 3412 | NM_017780.3(*CHD7*):c.2442+5G>C p.(?) | 18074359 |
| 2497–2498 | 3413–3414 | NM_017780.3(*CHD7*):c.6322G>A p.(Gly2108Arg) | 18074359 |
| 4241–4243 | 5963–5965 | N/A | 24548020 |
| 4244–4246 | 5966,5968,5970 | N/A | 16400610 |
| 4247–4252 | 5972–5977 | N/A | 20301296 |
| 4253–4255 | 5978–5980 | N/A | 29088501 |
| 4256 | 5981 | NM_017780.4(*CHD7*):c.4480C>T p.(Arg1494*) | 16615981 |
| 4257–4261 | 5983–5991 | N/A | 16615981 |
| 6264 | 9649 | N/A | 33184947 |
| 6265 | 9650 | N/A | 31929333 |
| 6268 | 9656 | N/A | 26187070 |
| 6269–6270 | 9657,9659 | N/A | 18978652 |
| 6271 | 9662 | N/A | 32384900 |
| 7266 | 11648 | NM_017780.3(*CHD7*):c.6850C>T p.(Arg2284*), de novo | doi.org/10.60723/7266 |

**Table S16. IMD49 (OMIM 617237)**

| **Patient ID** | **Photo ID** | **HGVS Nomenclature** | **Source (PMID, DOI, Submitter)** |
| --- | --- | --- | --- |
| 373 | 469 | NM_138576.3(*BCL11B*):c.2671delG p.(Ala891Profs*106) | 29985992 |
| 375 | 471 | NM_138576.3(*BCL11B*):c.2421C>G p.(Asn807Lys) | 29985992 |
| 377 | 473 | N/A | 29985992 |
| 378 | 474 | NM_138576.3(*BCL11B*):c.1495G>T p.(Glu499*) | 29985992 |
| 6209–6212 | 9555,9558,9561,9564 | N/A | 34900871 |
| 10610–10624 | 17680,17682,17684,17686,17688,17689,17695,17697,17699,17702–17710 | N/A | 37860968 |
| 10625–10627 | 17712,17715,17718 | NM_138576.4(*BCL11B*):c.427+1G>A p.(?) | 36176959 |
| 10628 | 17720 | NM_138576.4(*BCL11B*):c.2448_2461dup p.(Glu821Glyfs*28) | 36176959 |
| 10903 | 18208 | NM_138576.4(*BCL11B*):c.7C>A p.(Arg3Ser) | 31067316 |

**Table S17. Hyper-IgE Syndrome Type 1 (OMIM 147060)**

| **Patient ID** | **Photo ID** | **HGVS Nomenclature** | **Source (PMID, DOI, Submitter)** |
| --- | --- | --- | --- |
| 10754–10758 | 17939–17943 | N/A | 22769403 |
| 10760–10763 | 17945–17948 | N/A | 9709729 |
| 10770,10771,10781–10785 | 17955,17957,17966–17970 | N/A | 10053178 |
| 10793 | 17985 | NM_139276.3(*STAT3*):c.1145G>A p.(Arg382Gln) | 29368105 |
| 11264 | 18958 | NM_139276.3(*STAT3*):c.1145G>T p.(Arg382Leu) | A. Arlt |
| 13497 | 24034 | N/A | 21337117 |
| 13929 | 24986 | NM_139276.3(*STAT3*):c.2137G>C p.(Val713Leu) | M. Fasshauer |
| 13951 | 25081 | N/A | 8977516 |
| 13952 | 25083 | N/A | 3680819 |
| 13973 | 25159 | N/A | M. Fasshauer |
| 13992 | 25207 | NM_139276.3(*STAT3*):c.1145G>A p.(Arg382Gln) | 23623265 |
| 13993 | 25208 | NM_139276.3(*STAT3*):c.1145G>A p.(Arg382Gln) | 23623265 |
| 13994 | 25209 | NM_139276.3(*STAT3*):c.1145G>A p.(Arg382Gln) | 23623265 |
| 13996 | 25211 | N/A | 31668864 |
| 14313 | 26039 | NM_139276.2(*STAT3*):c.1909G>A p.(Val637Met) | P. Belleri |
| 14320 | 26056 | NM_139276.2(*STAT3*):c.1339C>G p.(His447Asp) | P. Belleri |

**Table S18. 22q11.2 Deletion Syndrome (OMIM 188400)**

| **Patient ID** | **Photo ID** | **HGVS Nomenclature** | **Source (PMID, DOI, Submitter)** |
| --- | --- | --- | --- |
| 8747 | 13829 | Chromosomal deletion (HGVS not applicable) | 10.1007/s00112-006-1322-7 |
| 8748 | 13831 | Chromosomal deletion (HGVS not applicable) | 10.1016/S1058-9813(02)00004-8 |
| 8749 | 13832 | Chromosomal deletion (HGVS not applicable) | 10.1016/S0031-3939(11)70532-7 |
| 8753 | 13838 | Chromosomal deletion (HGVS not applicable) | 17950858 |
| 9151 | 14507 | Chromosomal deletion (HGVS not applicable) | 10.1097/MD.0b013e3182060469 |
| 9154–9155 | 14510–14511 | Chromosomal deletion (HGVS not applicable) | 28328118 |
| 9157–9158 | 14513–14514 | Chromosomal deletion (HGVS not applicable) | 23342150 |
| 9161 | 14517 | Chromosomal deletion (HGVS not applicable) | 27189754 |
| 9162 | 14518 | Chromosomal deletion (HGVS not applicable) | 25123976 |
| 9163 | 14519 | Chromosomal deletion (HGVS not applicable) | 25317860 |
| 9164 | 14520 | Chromosomal deletion (HGVS not applicable) | 18512234 |
| 9165 | 14521 | Chromosomal deletion (HGVS not applicable) | 18554997 |
| 9166 | 14522 | Chromosomal deletion (HGVS not applicable) | 15004686 |
| 9167–9177 | 14523–14533 | Chromosomal deletion (HGVS not applicable) | 28328118 |
| 9178 | 14534 | Chromosomal deletion (HGVS not applicable) | 16424562 |
| 9179 | 14535 | Chromosomal deletion (HGVS not applicable) | 10.1007/s001080170110 |
| 9180 | 14537 | Chromosomal deletion (HGVS not applicable) | 21318064 |
| 9183 | 14540 | Chromosomal deletion (HGVS not applicable) | 24607194 |
| 9184 | 14541 | Chromosomal deletion (HGVS not applicable) | 21750639 |
| 9579 | 15278 | Chromosomal deletion (HGVS not applicable) | 28328118 |
| 10056 | 16729 | Chromosomal deletion (HGVS not applicable) | 10.1097/MD.0b013e3182060469 |
| 10246 | 17070 | Chromosomal deletion (HGVS not applicable) | 38050656 |
| 10266 | 17108 | Chromosomal deletion (HGVS not applicable) | doi.org/10.60723/10266 |
| 10537 | 17543 | Chromosomal deletion (HGVS not applicable) | doi.org/10.60723/10537 |
| 11042–11046 | 18483–18491 | Chromosomal deletion (HGVS not applicable) | 29263838 |
| 11047 | 18493 | Chromosomal deletion (HGVS not applicable) | 15831592 |
| 11048 | 18495 | Chromosomal deletion (HGVS not applicable) | 15831592 |
| 11049 | 18498 | Chromosomal deletion (HGVS not applicable) | 15831592 |
| 11127–11134 | 18639–18646 | Chromosomal deletion (HGVS not applicable) | B. Zirn |
| 11964–11979 | 20322–20342 | Chromosomal deletion (HGVS not applicable) | 25317860 |
| 11984 | 20349 | Chromosomal deletion (HGVS not applicable) | 21200182 |
| 12011 | 20381 | Chromosomal deletion (HGVS not applicable) | 17041934 |
| 12382 | 21126 | Chromosomal deletion (HGVS not applicable) | 25722758 |
| 13075 | 22984 | Chromosomal deletion (HGVS not applicable) | T. Niehues |
| 13500 | 24039 | Chromosomal deletion (HGVS not applicable) | 21337117 |
| 14318 | 26046 | Chromosomal deletion (HGVS not applicable) | A. M. Cueto-Gonzalez |
| 14321–14330 | 26058–26067 | Chromosomal deletion (HGVS not applicable) | 15889418 |
| 14395 | 26219 | Chromosomal deletion (HGVS not applicable) | 3399433 |
| 14862–14863 | 27369–27370 | Chromosomal deletion (HGVS not applicable) | 10.1016/B978-0-12-405546-9.00012-1 |
| 14869–14903 | 27380–27493 | Chromosomal deletion (HGVS not applicable) | 12910501 |
| 14905–14911 | 27512–27518 | Chromosomal deletion (HGVS not applicable) | 8434617 |
| 14912 | 27519 | Chromosomal deletion (HGVS not applicable) | 10979130 |

**Table S19. Cohen Syndrome (OMIM 216550)**

| **Patient ID** | **Photo ID** | **HGVS Nomenclature** | **Source (PMID, DOI, Submitter)** |
| --- | --- | --- | --- |
| 4910 | 4910 | NM_152564.4(*VPS13B*):c.62T>G p.(Leu21*) | 31825161 |
| 6710 | 6710 | NM_017890.5(*VPS13B*):c.3900+2_3900+3insT p.(Gln1301Serfs*) / NM_017890.5(*VPS13B*):c.7204+2T>C p.(?) | 24311531 |
| 6764 | 6764 | NM_152564.5(*VPS13B*):c.436C>T p.(Arg146*) / DelEX36-37 | 23188044 |
| 6765 | 6765 | NM_152564.5(*VPS13B*):c.10139_10143dupCGCCA p.(Ala3382Argfs*15) / DupEX9-12 | 23188044 |
| 6766 | 6766 | N/A | 23188044 |
| 6767 | 6767 | NM_152564.5(*VPS13B*):c.2074C>T p.(Arg692*) / NM_152564.5(*VPS13B*):c.5351_5352dup p.(Gln1785Serfs*21) | 23188044 |
| 6768 | 6768 | NM_152564.5(*VPS13B*):c.2074C>T p.(Arg692*) / NM_152564.5(*VPS13B*):c.5351_5352dup p.(Gln1785Serfs*21) | 23188044 |
| 6769 | 6769 | NM_152564.5(*VPS13B*):c.6940-2A>G p.(?) / DelEX36 | 23188044 |
| 6770 | 6770 | NM_017890.5(*VPS13B*):c.9400-2A>G p.(?) / DelEX36 | 23188044 |
| 6771 | 6771 | c.1733delT / NM_017890.4(*VPS13B*):c.11695_11698delAGTG p.(Ser3901Argfs*40) | 23188044 |
| 6772 | 6772 | N/A | 23188044 |
| 6773 | 6773 | DelEx43-44 / NM_152564.5(*VPS13B*):c.7643_7644delTCinsAA p.(Phe2548*) | 23188044 |
| 6774 | 6774 | NM_152564.5(*VPS13B*):c.3427C>T p.(Arg1143*) / NM_152564.5(*VPS13B*):c.10880C>T p.(Thr3627Ile) | 23188044 |
| 6775 | 6775 | NM_017890.5(*VPS13B*):c.8515C>T p.(Arg2839*) | 23188044 |
| 6776 | 6776 | NM_017890.5(*VPS13B*):c.1220delA p.(Gln407fs*418) / NM_017890.5:c.7286delT p.(Val2429fs*2430) | 23188044 |
| 6777 | 6777 | NM_152564.5(*VPS13B*):c.916_917delGA p.(Asp306Tyrfs*9) / NM_152564.5:c.1006C>T p.(Gln336*) | 23188044 |
| 6778 | 6778 | NM_152564.5(*VPS13B*):c.916_917delGA p.(Asp306Tyrfs*9) / NM_152564.5(*VPS13B*):c.1006C>T p.(Gln336*) | 23188044 |
| 6779 | 6779 | DupEX31-33 / DupEX31-33 | 23188044 |
| 6780 | 6780 | DupEX31-33 / DupEX31-33 | 23188044 |
| 8072 | 8072 | N/A | doi.org/10.60723/8072 |
| 9532 | 9532 | N/A | doi.org/10.60723/9532 |

**Table S20. IMD33 (OMIM 300636)**

| **Patient ID** | **Photo ID** | **HGVS Nomenclature** | **Source (PMID, DOI, Submitter)** |
| --- | --- | --- | --- |
| 13498 | 24035 | N/A | 21337117 |
| 14138 | 25614 | NM_001099857.5(*IKBKG*):c.1250G>A p.(Cys417Tyr) | 15100680 |
| 14139 | 25615 | NM_001099857.5(*IKBKG*):c.1167insC p.(Glu390Argfs*5) | 15100680 |
| 14142 | 25618 | NM_001099857.5(*IKBKG*):c.1249T>C p.(Cys417Arg) | 11047757 |
| 14144 | 25621 | NM_001099857.5(*IKBKG*):c.1171G>T p.(Glu391*) | 11047757 |
| 14146 | 25624 | NM_001099857.5(*IKBKG*):c.1250G>T p.(Cys417Phe) | 11047757 |
| 14147 | 25626 | NM_001099857.5(*IKBKG*):c.1167insC p.(Glu390Argfs*5) | 11047757 |

**Table S21. Hennekam Lymphangiectasia-Lymphedema Syndrome 2 / Van Maldergem Syndrome 2 (OMIM 616006/615546)**

| **Patient ID** | **Photo ID** | **HGVS Nomenclature** | **Source (PMID, DOI, Submitter)** |
| --- | --- | --- | --- |
| 1378 | 1804 | NM_024582.4(*FAT4*):c.7001T>A p.(Ile2334Asn) | 29681106 |
| 1379 | 1812 | NM_024582.4(*FAT4*):c.7001T>A p.(Ile2334Asn) | 29681106 |
| 6597 | 10185 | N/A | 10.1007/s00439-014-1456-y |
| 10856-10872 | 18098-18121 | N/A | 12376947 |
| 10873,10908–10910 | 18122,18222–18225 | N/A | 2624276 |
| 14926 | 27554 | NM_001291303.3(*FAT4*):c.10876T>G p.(Tyr3626Asp) | T. Kallinich |
| 14951 | 27595 | NM_024582.4(*FAT4*):c.12476G>T p.(Cys4159Phe); NM_024582.4(*FAT4*):c.13193G>A p.(Cys4398Tyr) | 24056717 |

**Table S22. Ataxia-Telangiectasia (OMIM 208900)**

| **Patient ID** | **Photo ID** | **HGVS Nomenclature** | **Source (PMID, DOI, Submitter)** |
| --- | --- | --- | --- |
| 9400 | 15007 | N/A | doi.org/10.60723/9400 |
| 9473 | 15084 | N/A | doi.org/10.60723/9473 |
| 9474 | 15085 | N/A | doi.org/10.60723/9474 |
| 10696 | 17840 | N/A | 13775796 |
| 10788 | 17975 | N/A | 21337117 |
| 11692 | 19918 | N/A | S. Wiethoff |
| 13945 | 25071 | N/A | 21827897 |
| 13946 | 25073 | N/A | 14229760 |
| 13967 | 25108 | N/A | 14229760 |
| 13972 | 25154 | N/A | 25040471 |
| 15471 | 28749 | N/A | 25040471 |
| 15472 | 28750 | N/A | 29249681 |
| 15474 | 28753 | N/A | 29249681 |
| 15475 | 28755 | N/A | 29249681 |
| 15476 | 28757 | N/A | 30579816 |
| 15477 | 28759 | NM_000051.4(*ATM*):c.3214G>T p.(Glu1072*); NM_000051.4(ATM):c.8147T>C p.(Val2716Ala) | 24954719 |
| 15478 | 28762 | NM_000051.4(*ATM*):c.467G>A p.(Trp156*); NM_000051.4(*ATM*):c.1122_1123del p.(Glu376Ilefs*2) | 21827897 |
| 15479 | 28767 | N/A | 21827897 |

**Table S23. Barth Syndrome (OMIM 302060)**

| **Patient ID** | **Photo ID** | **HGVS Nomenclature** | **Source (PMID, DOI, Submitter)** |
| --- | --- | --- | --- |
| 3777 | 5189 | NM_000116.5(*TAZ*):c.589G>A p.(Gly197Arg) | 19648820 |
| 3778 | 5190 | NM_000116.5(*TAZ*):c.118A>G p.(Asn40Asp) | 19648820 |
| 3779 | 5191 | NM_000116.5(*TAZ*):c.83_85del p.(Val28del) | 19648820 |
| 3781 | 5193 | NM_000116.5(*TAZ*):c.589G>A p.(Gly197Arg) | 19648820 |
| 3782 | 5194 | NM_000116.5(*TAZ*):c.207C>G p.(His69Gln) | 19648820 |
| 3784 | 5196 | NM_000116.5(*TAZ*):c.589G>A p.(Gly197Arg) | 19648820 |
| 11277 | 19071 | NM_181311.4(*TAZ*):c.452-3C>G p.(?) | doi.org/10.60723/11277 |

**Table S24. Vici Syndrome (OMIM 615068)**

| **Patient ID** | **Photo ID** | **HGVS Nomenclature** | **Source (PMID, DOI, Submitter)** |
| --- | --- | --- | --- |
| 454 | 565 | NM_020964.3(*EPG5*):c.1007A>G p.(Gln336Arg) | 26917586 |
| 5673 | 8537 | N/A | 26395118 |
| 9213 | 14597 | N/A | 36204321 |
| 9214 | 14598 | N/A | 36204321 |
| 10881 | 18140 | NM_020964.3(*EPG5*):c.1007A>G p.(Gln336Arg); NM_020964.3(EPG5):c.2554-5A>G p.(?) | 36204321 |
| 10882 | 18141 | NM_020964.3(*EPG5*):c.5993C>G p.(Ser1998); hom | 36204321 |
| 10892 | 18151 | NM_020964.3(*EPG5*):c.3481C>T p.(Arg1161*) | 23222957 |

**Table S25. Rothmund-Thomson Syndrome, Type 2 (OMIM 268400)**

| **Patient ID** | **Photo ID** | **HGVS Nomenclature** | **Source (PMID, DOI, Submitter)** |
| --- | --- | --- | --- |
| 449 | 560 | N/A | 26032705 |
| 2122 | 2883 | N/A | 25120469 |
| 2123 | 2884 | N/A | 1430398 |
| 2124 | 2890 | N/A | 17372760 |
| 2125 | 2892 | N/A | 29367366 |
| 2126 | 2899 | N/A | 29462647 |
| 2127 | 2900 | NM_004260.4(*RECQL4*):c.1048_1049delAG p.(Arg350Glyfs*21); NM_004260.4(*RECQL4*):c.1391-1G>A p.(?) | 28039508 |
| 3084 | 4279 | NM_004260.4(*RECQL4*):c.1573delT p.(Cys525Alafs*33) | 12838562 |
| 3085 | 4280 | N/A | 11471165 |
| 3738 | 5146 | N/A | 30821407 |
| 3739 | 5147 | NM_004260.4(*RECQL4*):c.1568G>C p.(Ser523Thr); NM_004260.4(*RECQL4*):c.3021_3022del p.(Cys1008Profs*24) | 29642415 |
| 3740 | 5148 | NM_004260.3(*RECQL4*):c.2412_2420del p.(Ala805_Arg807del) | 29642415 |
| 3985 | 5533 | NM_004260.4(*RECQL4*):c.1236G>A p.(Trp412*); NM_004260.4(*RECQL4*):c.1573delT p.(Cys525Alafs*33) | 24635570 |
| 3986 | 5534 | NM_004260.4(*RECQL4*):c.2590C>T p.(Gln864*); NM_004260.4:c.1391-1G>A p.(?) | 24635570 |
| 3987 | 5535 | NM_004260.3(*RECQL4*):c.2272C>T p.(Arg758*); NM_004260.3(*RECQL4*):c.2492_2493delAT p.(His831Argfs*52) | 24518840 |
| 12652 | 21936 | NM_004260.4(*RECQL4*):c.2590C>T p.(Gln864*); NM_004260.4(*RECQL4*):c.1483+27_1483+37del p.(?) | 36164748 |

**Table S26. Trichohepatoenteric Syndrome 1 and 2 (OMIM 222470 / 614602)**

| **Patient ID** | **Photo ID** | **HGVS Nomenclature** | **Source (PMID, DOI, Submitter)** |
| --- | --- | --- | --- |
| 10832 | 18042 | N/A | 23302111 |
| 10833 | 18043 | N/A | 23302111 |
| 10834 | 18044 | N/A | 23302111 |
| 10899 | 18191 | NM_014639.3(*SKIC3*):c.4572G>A p.(Trp1524*) | 29383842 |
| 14549 | 26461 | N/A | 22444670 |
| 14550 | 26462 | N/A | 22444670 |
| 14561 | 26498 | NM_014639.4(*SKIC3*):c.2125C>T p.(His709Tyr) | 35108801 |

**Table S27. Wiedemann-Steiner Syndrome (OMIM 605130)**

| **Patient ID** | **Photo ID** | **HGVS Nomenclature** | **Source (PMID, DOI, Submitter)** |
| --- | --- | --- | --- |
| 1495–1514 | 1970–2012 | N/A | 33783954 |
| 2142 | 2923 | NM_001197104.1(*KMT2A*):c.3837delT p.(Pro1281Leufs*75) | 30305169 |
| 2143 | 2924 | NM_001197104.1(*KMT2A*):c.10752dup p.(Gly3585Argfs*8) | 30305169 |
| 2145 | 2926 | NM_001197104.2(*KMT2A*):c.11716C>T p.(Arg3906Cys) | 30305169 |
| 2146 | 2927 | NM_001197104.2(*KMT2A*):c.3503G>A p.(Gly1168Asp) | 30305169 |
| 2147 | 2928 | NM_001197104.2(*KMT2A*):c.3241C>T p.(Arg1081*) | 30305169 |
| 2150 | 2930 | NM_001197104.2(*KMT2A*):c.5871T>A p.(Tyr1957*) | 30305169 |
| 2152 | 2933 | NM_001197104.2(*KMT2A*):c.10837C>T p.(Gln3613*) | 30305169 |
| 2153 | 2934 | NM_001197104.2(*KMT2A*):c.6052delG p.(Glu2018Asnfs*7) | 30305169 |
| 2154 | 2936 | NM_001197104.2(*KMT2A*):c.901C>T p.(Arg301*) | 30305169 |
| 2812–2822 | 3846–3859 | N/A | 22795537 / 27759909 / 29203834 |
| 2824 | 3864 | NM_001197104.1(*KMT2A*):c.152_186del p.(Pro51Argfs*84) | 28359930 |
| 3044 | 4238 | NM_001197104.1(*KMT2A*):c.4012+2T>A p.(?) | 32337850 |
| 3080 | 4275 | NM_001197104.2(*KMT2A*):c.7546C>T p.(Gln2516*) | 33043602 |
| 3464–3490 | 4801–4836 | N/A | 33783954 |
| 4815 | 7042 | N/A | 32128942 |
| 4880–4881 | 7190,7192 | N/A | 31710778 |
| 5053 | 7484 | N/A | 31168168 |
| 5198 | 7774 | N/A | 30549396 |
| 5962 | 9025 | NM_001197104.1(*KMT2A*):c.3247C>T p.(Arg1083*) | 25929198 |
| 7155 | 11366 | NM_001197104.1(*KMT2A*):c.3580T>C p.(Cys1194Arg) | doi.org/10.60723/7155 |
| 8555 | 13434 | N/A | doi.org/10.60723/8555 |
| 10247 | 17071 | NM_001197104.2(*KMT2A*):c.10217C>A p.(Ser3406*) | 38050656 |
| 11332 | 19180 | NM_001197104.1(*KMT2A*):c.883_886del p.(Lys295Glyfs*17) | doi.org/10.60723/11332 |
| 11641 | 19803 | N/A | A. Peruzzi |
| 12884 | 22557 | N/A | doi.org/10.60723/12884 |
| 13938 | 25034 | N/A | K. Uppal |
| 15389 | 28545 | NM_001197104.2(*KMT2A*):c.9133C>T p.(Gln3045*) | doi.org/10.60723/15389 |
| 15912 | 29804 | NM_001197104.2(*KMT2A*):c.173dup p.(Ala59Glyfs*88) | 38397201 |
| 15913 | 29805 | NM_001197104.2(*KMT2A*):c.6158+1del p.(?) | 38397201 |
| 15914 | 29806 | NM_001197104.2(*KMT2A*):c.3241C>T p.(Arg1081*) | 38397201 |
| 15932 | 29858 | NM_001197104.2(*KMT2A*):c.3634G>A p.(Ala1212Pro) | 10826636 |

5. **Supplementary Figures with legends**

**Supplementary Figure 1. Evidence level of a phenotypic match** (shown here for Gestalt score data in Nijmegen Breakage Syndrome (NBS)

Gestalt score is defined as the minimum cosine distance in the CFPS to (another) individual diagnosed with NBS. Then, for a grid of Gestalt score thresholds, the corresponding likelihood ratio (LR+) as well as bootstrapped 95% confidence intervals are derived and compared to ACMG evidence level cut-offs from Tavtigian et al. (upper panel). This results in evidence thresholds for the Gestalt score (vertical dashed lines) if the lower bound of the 95% confidence interval exceeds the corresponding threshold. The lower panel shows the cumulative distribution function within the NBS and GMDB cohorts, respectively, and indicates which proportion would reach the corresponding ACMG evidence level.

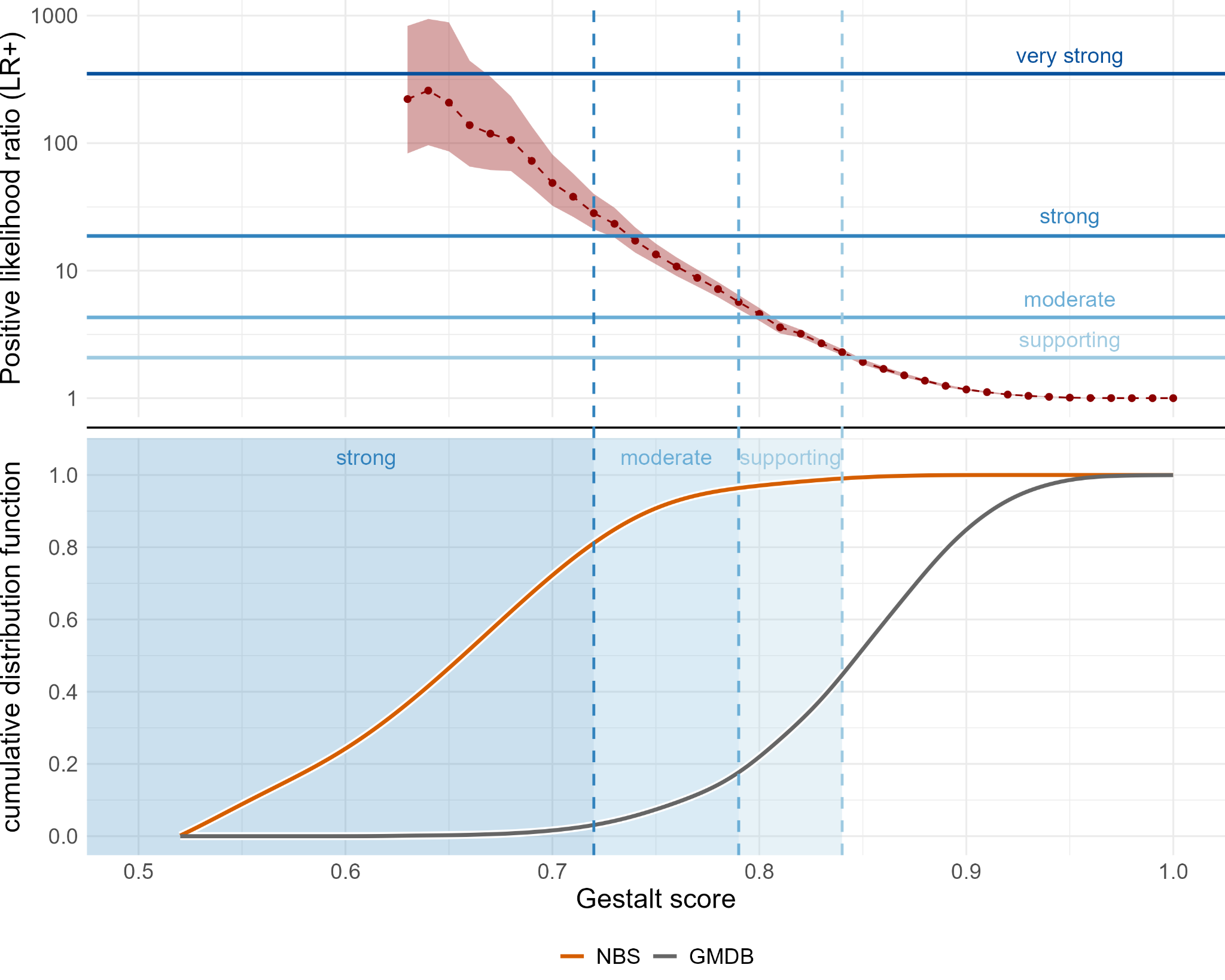

**Supplementary Figure 2. Overlap of cases across neurodevelopmental and immune system categories.**
A) The Venn diagram illustrates the overlap of cases across neurodevelopmental and immune system categories. Each circle represents a distinct category, and intersections indicate cases that share phenotypic features (HPO terms) across both the categories. The numbers reflect the case counts associated with each category, with the intersection indicating cases annotated with both immune and neurodevelopmental HPO terms. B) UMAP projection of IEI cases based on phenotypic profiles. Uniform Manifold Approximation and Projection (UMAP) of IEI patient cases with neurodevelopmental and immune-related HPO terms. Each point represents a patient, embedded using UMAP based on their HPO phenotype profile. As reference, all OMIM diseases (gray points in the background) were included using their HPO annotations to provide phenotypic context. Colored dots represent the patient cases: blue indicates cases with at least one neurodevelopmental term (and no immune-related term), yellow indicates cases with at least one immune-related term (and no neurodevelopmental term), and brown denotes overlap cases with at least one term from both categories. The partial separation of clusters and presence of a phenotypic continuum suggest both distinct and overlapping phenotypic patterns between immune and neurodevelopmental conditions

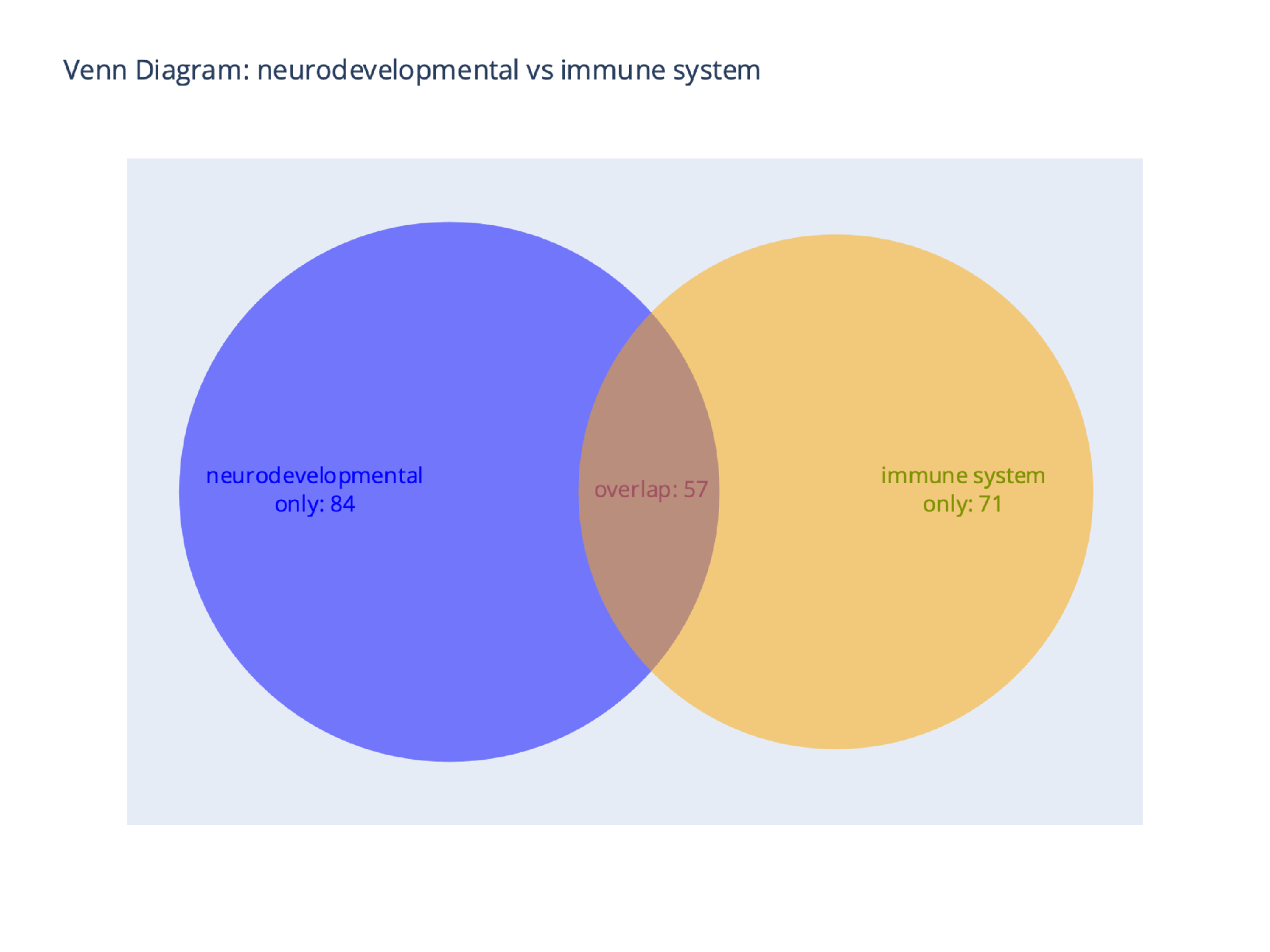

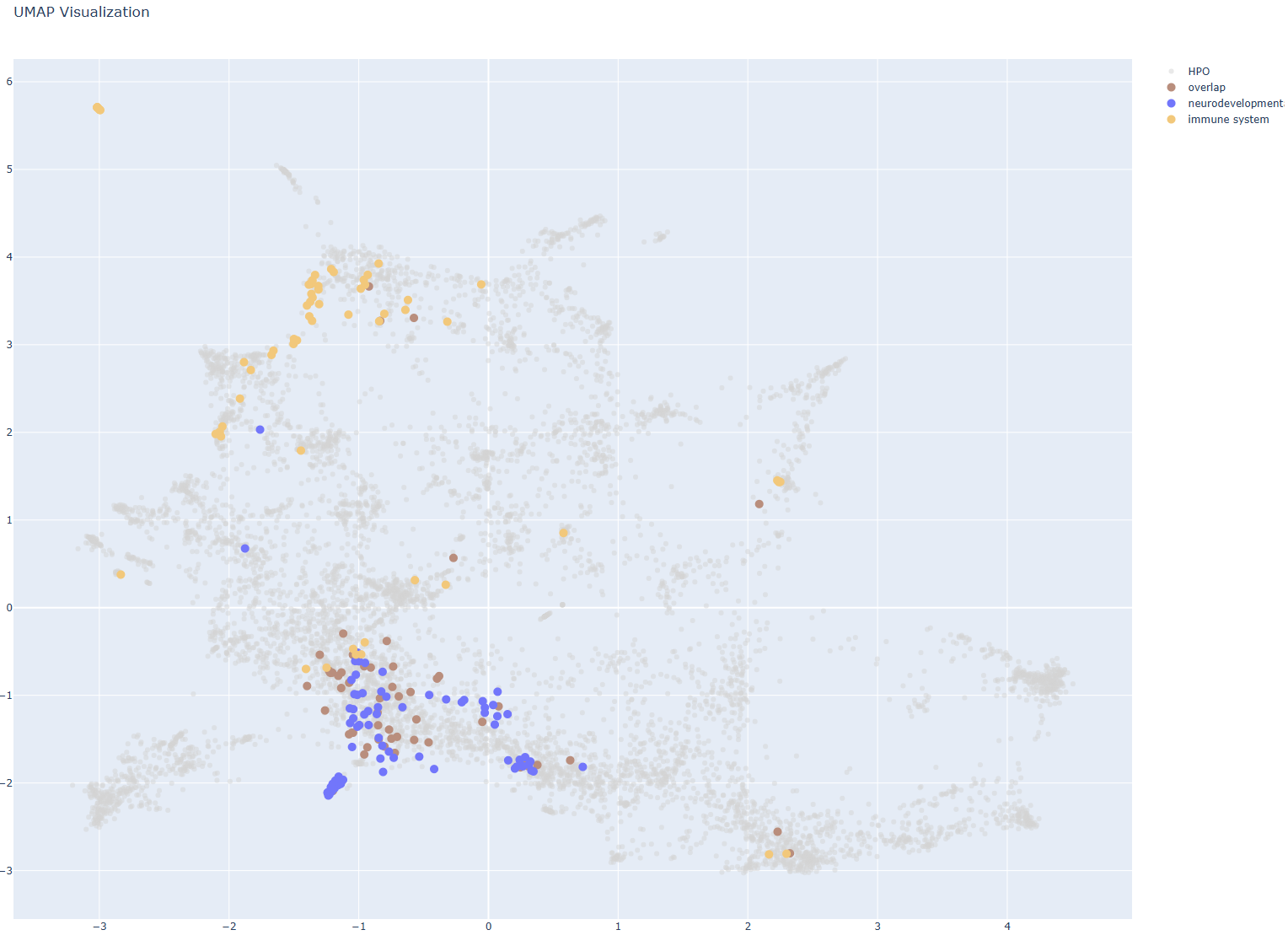
